# Genetic liability to Psychiatric Traits and Cardiac Arrhythmias: A Mendelian Randomization Study

**DOI:** 10.64898/2026.12.15.26370560

**Authors:** Jiqiu Hou, Junqing Wang, Yuze Ma, Yinbo Wang, Haibin Zhao

## Abstract

**Background/Objectives:** Psychiatric disorders, especially depression and anxiety, often coexist with atrial fibrillation (AF) and other arrhythmias. Which psychiatric traits are genetically associated with arrhythmia, and through which cardiac traits, is still unclear.

**Methods:** This study applied prespecified two-sample Mendelian randomization (MR) to six psychiatric traits and seven arrhythmia outcomes, with sensitivity and negative-control analyses. We examined nine electrophysiological and atrial measures, colocalization and mediation, and repeated one analysis in UK Biobank.

**Results:** Depression and anxiety liability were associated with AF (ORs 1.21 [95% CI 1.13–1.30] and 1.16 [1.07–1.25] per unit log odds) and paroxysmal tachycardia (1.24 [1.15–1.34] and 1.32 [1.18–1.47]). In UK Biobank, the depression–paroxysmal tachycardia estimate was 1.42 (1.19–1.69) in prespecified unfiltered analysis but 1.01 (0.91–1.12) after filtering; palpitations gave 1.58 (1.29–1.93). PTSD was associated with AF (1.18 [1.06–1.31]), but its instruments were also associated with a negative-control outcome. Two-step MR suggested an indirect effect of depression on AF through smoking initiation (about 24%; 95% interval 12–44%). No trait was associated with bradyarrhythmias, conduction disorders or any cardiac measure.

**Conclusions:** Genetic liability to depression and anxiety was associated with higher odds of AF and paroxysmal tachycardia. The paroxysmal tachycardia estimates depended on instrument filtering and were matched by palpitations, so symptom-related detection cannot be excluded. No measured electrophysiological trait explained these associations.

## 1. Introduction

Depression, anxiety and post-traumatic stress disorder (PTSD) are common in people with cardiac arrhythmia, and people with these conditions have more atrial fibrillation (AF) and other tachyarrhythmias than those without. Emotional states can also precede individual episodes: in diary studies, negative emotion preceded symptomatic AF, and anger or anxiety preceded ventricular arrhythmia in patients with implanted defibrillators [1,2]. These observations do not show that psychiatric illness causes arrhythmia. Smoking, obesity, medication and contact with health services differ between people with and without psychiatric disorders, and an unpredictable arrhythmia is itself a source of anxiety and low mood.

Mendelian randomization (MR) uses inherited variants as instruments for an exposure and is less exposed to confounding and reverse causation than observational comparisons. Several MR studies have reported that genetic liability to depression is associated with AF. Su et al. extended the comparison to other arrhythmias and reported associations with paroxysmal tachycardia and atrioventricular block, and Zhou et al. identified hypertension and obesity as mediators [3–5]. These studies leave three matters open. The associations have not been examined with methods that separate a causal effect from shared genetic background, with negative-control outcomes, or against the effects of the same liabilities on other diseases. Intermediate cardiac phenotypes such as heart rate, conduction intervals and atrial size have been examined alongside arrhythmic disorders for schizophrenia [6] but, to our knowledge, not systematically for depression or anxiety. And candidate behavioural and cardiometabolic mediators have not been tested alongside these cardiac phenotypes in one framework.

The present study adds three things to this literature. It reports the associations with AF and paroxysmal tachycardia together with the checks that bear on their credibility, including a negative-control result that changes the reading of the PTSD association. It tests nine electrocardiographic (ECG), autonomic and left atrial measures as possible intermediate phenotypes, through genetic correlation, bidirectional MR, colocalization at shared loci and mediation analysis. And it estimates how much of the association may run through smoking and other risk factors. We set out which questions the data answer and which mechanisms they cannot separate (Figure 1).

**Figure 1.**
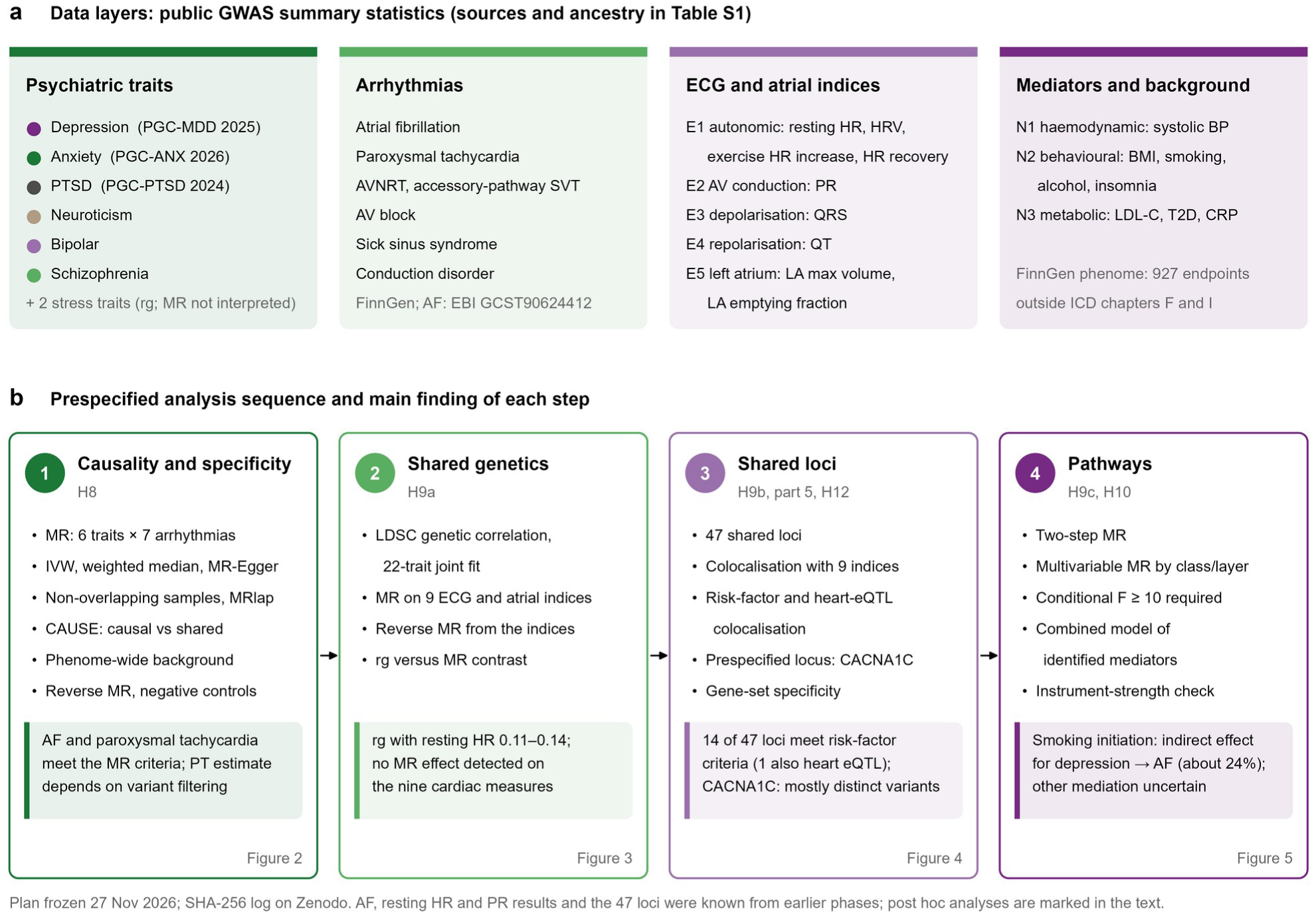
Study design. (a) The four layers of data: psychiatric traits, arrhythmia outcomes, ECG, autonomic and left atrial measures, and candidate behavioural and cardiometabolic mediators. (b) The four analytical steps, the hypotheses tested at each step and the main finding of each. The associations with AF, resting heart rate and PR interval and the 47 shared loci were known from earlier phases; the remaining analyses were prespecified in the plan of 27 November 2026 unless marked post hoc in the text.

## 2. Materials and Methods

### 2.1. Study design and analysis plan

All analyses used publicly available summary statistics from genome-wide association studies (GWAS). The work was the third phase of a project and has three kinds of result, which we label throughout. (1) Results known before the plan was written. The earlier phases had estimated genetic correlations and MR effects between four psychiatric traits (depression, anxiety, PTSD and neuroticism) and AF, resting heart rate, PR interval, heart rate variability, atrioventricular block and sick sinus syndrome, and had identified 47 loci shared between these psychiatric traits and AF, heart rate or PR interval. The associations of depression, anxiety and PTSD with AF were therefore already known. (2) Prespecified analyses. The plan for the present phase was frozen on 27 November 2026, before any of its computations; it listed the earlier results as known and restricted new hypothesis tests to analyses not yet seen. Operational details were fixed in dated addenda written before the computation each one governed. (3) Post hoc analyses, added after results had been seen (Section 2.9); these change no verdict under the plan. One of them, the replication in UK Biobank, had its estimator and decision rule fixed before its outcome data were opened.

The plan, the addenda, every script and every result file were logged with SHA-256 hashes. The hashes establish that the files are unchanged; the order of events is documented by the dated entries of the log and the time stamps of the run logs, not by a public registry, so we describe the study as prespecified and not as preregistered. The plan, addenda, scripts and log are deposited in Zenodo (https://doi.org/10.5281/zenodo.24665453), and those of the first phase separately (https://doi.org/10.5281/zenodo.24449573). Reporting follows STROBE-MR and STREGA [7,8]; both checklists are provided.

### 2.2. Data sources

Table S1 lists every data set with its source, accession, ancestry, phenotype definition and sample size. All data sets were of European ancestry except the QT interval GWAS, a multi-ancestry meta-analysis in which 86,165 of 117,532 participants were of European ancestry [9]; its use was a deviation from the planned restriction to European ancestry, and the QT results were checked in European-ancestry data (Section 2.9). Six psychiatric traits were analysed as exposures: depression (412,305 cases), anxiety disorders (122,083 cases), PTSD, neuroticism, bipolar disorder and schizophrenia [10–15]. Bipolar disorder and schizophrenia were added as an extension to the four traits of the earlier phases and were treated as exposures in their own right, not as negative controls. Two further traits, reaction to severe stress and adjustment disorders (FinnGen) and self-reported stressful life events (UK Biobank), had only one to three genome-wide significant variants. They were used in the genetic-correlation analyses; their MR estimates are listed in Table S2c but are not interpreted.

Seven arrhythmia outcomes were studied. Paroxysmal tachycardia (ICD-10 I47, which combines supraventricular and ventricular forms; 13,493 cases), atrioventricular block (8,716 cases) and conduction disorders (15,325 cases) came from FinnGen release 13 [16]. AF came from the European-ancestry meta-analysis of Yuan et al. (228,926 cases and 1,611,415 controls; GWAS Catalog GCST90624412) [17], sick sinus syndrome from Thorolfsdottir et al. (6,189 cases) [18], and atrioventricular nodal re-entrant tachycardia (1,914 cases) and accessory-pathway tachycardia (2,452 cases) from the European-ancestry analysis of Weng et al. [19]. Sick sinus syndrome and the two supraventricular subtypes had low power (heritability Z below 4), and their results are reported as supplementary.

Nine cardiac measures were grouped into five prespecified classes: autonomic regulation (resting heart rate, heart rate variability, heart rate increase during exercise and heart rate recovery at 10 s), atrial and atrioventricular conduction (PR interval), ventricular conduction (QRS duration), repolarization (QT interval), and atrial structure and function (indexed maximum left atrial volume and left atrial total emptying fraction). We refer to them as the measured cardiac traits; they are not all resting measures. A tenth measure, P-wave duration, belonged to the planned conduction class but was analysed after the other results were known (Section 2.9); the nine measures above are those of the prespecified analyses. Candidate non-electrophysiological mediators were arranged in three layers: systolic blood pressure; body mass index, smoking initiation, drinks per week and insomnia; and LDL cholesterol, type 2 diabetes and C-reactive protein. For binary traits the sample size used in the analyses was the effective sample size. Table S1 gives the case and control numbers of each release and notes two points on this column: for AF the per-variant sample size of the source file was rescaled to the effective sample size, and for schizophrenia the effective sample size supplied in the file is about half the value implied by the case and control numbers. MR estimates do not depend on the sample size; Steiger filtering does.

The exposure and outcome GWAS were not independent samples. The depression and anxiety GWAS both included FinnGen, from which paroxysmal tachycardia, atrioventricular block and conduction disorders were taken, and both shared UK Biobank, FinnGen, HUNT and the Million Veteran Program with the AF meta-analysis; the depression GWAS also shared deCODE with it (Table S13). The cohorts shared with the AF meta-analysis contributed 64% of the cases in the depression GWAS and 57% of those in the anxiety GWAS; FinnGen contributed 6% and 8%. The number of individuals included in both an exposure and an outcome GWAS cannot be determined from summary statistics.

### 2.3. Mendelian randomization

Instruments were variants associated with the exposure at P < 5 × 10⁻⁸ with F > 10, clumped at r² < 0.001 within 10,000 kb against the 1000 Genomes Phase 3 European panel. The major histocompatibility complex region (GRCh37 chr6:25–34 Mb) was excluded and palindromic variants with allele frequency between 0.42 and 0.58 were removed. The main estimator was inverse-variance weighting (IVW) with multiplicative random effects; the weighted median [20] and MR-Egger [21] were sensitivity analyses, and MR-PRESSO [22] results are reported in the supplementary tables. Analyses were run with TwoSampleMR [23]. For binary exposures, estimates are ORs per unit increase in the log odds of the exposure. This scale refers to lifelong genetic liability; it does not describe an episode of illness and cannot be converted directly into absolute risk.

The handling of individual variants differed between phases. In the first analyses (AF, resting heart rate and PR interval) all harmonized instruments were used. In the later analyses (all other outcomes) variants that explained more variance in the outcome than in the exposure were removed (variant-level Steiger filtering [24]), with variance explained computed from P values and sample sizes. When the outcome GWAS is much smaller than the exposure GWAS, this rule removes variants with larger outcome associations for reasons of sampling error alone. The prespecified estimates are reported as the main results, and Section 2.9 describes the post hoc comparison of filtering rules.

False discovery rates were controlled by the Benjamini–Hochberg method [25] within families fixed in advance. The families relevant to the main results are the forward family of the first analyses (four psychiatric traits with AF, resting heart rate and PR interval; 12 tests) and the arrhythmia family of the present phase (14 tests, of which the four tests of paroxysmal tachycardia with depression, anxiety, PTSD and neuroticism are interpreted); atrioventricular block, sick sinus syndrome and conduction disorders belonged to the families of the first phase, and cardiac measures and the two extension traits formed further families (Table S2). An association was counted as meeting the MR criteria only if four conditions held: IVW q < 0.05, a weighted-median estimate in the same direction, a Steiger test supporting the forward direction, and P < 0.05 after MRlap correction. Reverse MR, from arrhythmia or cardiac measures to psychiatric traits, was exploratory. Body mass index and systolic blood pressure were run first as positive-control exposures for AF.

### 2.4. Bias checks and comparison with other diseases

(1) CAUSE (Causal Analysis Using Summary Effect estimates; version 1.2.0, default settings) compares a model with a causal effect against a model in which the association arises from shared genetic factors [26]; a one-sided P < 0.05 for the causal model was read as support for causality. The P value is a comparison of models and is distinct from the posterior interval of the causal effect. (2) MRlap corrects IVW estimates for weak instruments, winner’s curse and sample overlap [27]. MRlap works on a standardized scale and selects its own instruments, so we compare its corrected and uncorrected estimates with each other and do not place them on the OR axis (Table S3b,c). The ratio of the two does not separate the contributions of the three sources of bias. (3) Ease of skin tanning and hair colour were used as negative-control outcomes to detect residual population stratification [28], for depression, anxiety, PTSD and neuroticism (eight tests). (4) To place the arrhythmia estimates among the effects of the same liabilities on diagnosed disease, we estimated the IVW effect of depression and anxiety liability on every FinnGen release 13 binary endpoint with at least 2,000 cases, with the same instruments and no variant-level filter. The comparison set comprised the 927 endpoints remaining after exclusion of psychiatric, circulatory, cardiometabolic, alcohol-related, drug-purchase and quantitative categories. The plan defined a background P value as the proportion of these endpoints with a Z statistic at least as large as that of the arrhythmia endpoint. Because Z depends on the number of cases, and because the endpoints are correlated and include real consequences of psychiatric liability, we treat the comparison as descriptive and report the position of each arrhythmia endpoint by effect size as well as by Z (Table S4a,c). This analysis used the FinnGen AF endpoint, not the AF GWAS of the main analysis.

### 2.5. Genetic correlation

Genetic correlations were estimated by linkage disequilibrium score regression in GenomicSEM, with 22 traits fitted jointly [29,30]. Estimates already known from the earlier phases were cited and not retested; new estimates were corrected within their families. GenomicSEM increases the number of jackknife blocks when more than 18 traits are fitted together, so standard errors from fits with different numbers of traits differ by a few per cent; point estimates are unaffected. A class of cardiac measures was counted as sharing genetic basis with psychiatric traits (hypothesis H9a) if at least one measure in the class was correlated with at least two psychiatric traits at q < 0.05.

### 2.6. Shared loci and colocalization

The 47 lead variants of the shared loci (53 locus-by-trait-pair rows) were analysed with coloc.abf (p1 = p2 = 1 × 10⁻⁴, p12 = 5 × 10⁻⁶) within ±500 kb [31]. A row was flagged as carrying an electrophysiological feature (H9b) when both the cardiac trait that defined the locus and the psychiatric trait colocalized with a cardiac measure at a posterior probability of a shared causal variant (PP.H4) of at least 0.8; the measure that defined a locus was not used to flag it. Two kinds of evidence were then recorded for each locus. The risk-factor criterion was met if the lead variant or a proxy (r² ≥ 0.8) was genome-wide significant for one of the mediator traits and the psychiatric trait colocalized with that trait (PP.H4 ≥ 0.8). The cardiac eQTL criterion was met if a gene colocalized with both traits in GTEx v8 heart tissue (atrial appendage or left ventricle; eQTL Catalogue [32]; computed in the earlier phase within ±1 Mb). The plan assigned each locus to one class in a fixed order (risk factor–metabolic, then cardiac expression, then undetermined). Because the two criteria have different thresholds and can both be met, we report them side by side as well as the prespecified class, and we do not compare the two mechanisms by counting classes.

One region was specified in advance because of its known links to both psychiatric disorders and cardiac calcium-channel disease: *CACNA1C* ±500 kb (GRCh37 chr12:1,579,952–3,307,115). All eight psychiatric traits were tested against 14 cardiac traits (112 pairs), and each pair was called as distinct variants (posterior probability PP.H3 ≥ 0.8), a shared causal variant (PP.H4 ≥ 0.8) or inconclusive. Pairs with a shared variant were followed up with *CACNA1C* expression in heart and 13 brain tissues. coloc.abf assumes at most one causal variant per trait in a region.

### 2.7. Mediation

Mediation was examined for the five associations that met the MR criteria. In the first step the effect of the exposure on each candidate mediator was estimated by univariable MR. In the second step the effect of the mediator on the outcome was estimated by multivariable MR with the exposure in the model. The indirect effect was the product of the two coefficients with a delta-method standard error, and the proportion mediated was the indirect effect divided by the total effect [33]. A trait was identified as a mediator when the first step had q < 0.05 within the association, the second step had P < 0.05, and the Steiger test supported the direction from exposure to mediator. Direct effects were also estimated with each class of cardiac measures, each layer and all layers in the model (hypotheses H9c and H10). Instrument strength was assessed with the conditional F statistic of Sanderson et al., computed with the sampling covariance between exposures set to zero [34]; models in which any conditional F was below 10 were labelled weak and were not used for judgement. With binary mediators the product method is an approximation, and multivariable MR was not corrected for sample overlap.

### 2.8. Cell-type and gene-set analyses

Two prespecified analyses asked whether the signal concentrates in autonomic neurons. H11 tested, in MAGMA gene-property models, whether genes with higher expression in seven autonomic-related neuron types than in the other 27 neuron types (Human Protein Atlas single-nucleus brain data; noradrenergic, cholinergic, serotonergic, orexinergic, neurosecretory, and hypothalamic and brainstem glutamatergic neurons) were more strongly associated with each trait, conditional on average expression across neurons and average expression across GTEx tissues. Twelve traits were corrected together. H12 tested whether genes at the shared loci were more specific to these neuron types (H12a) or to cardiac pacemaker–conduction cells (H12c) than 10,000 random gene sets matched on gene length and expression. Expression in a reference tissue cannot exclude effects that arise only in particular states.

### 2.9. Post hoc analyses

Two groups of analyses were added after the main results were known. Each was described in an addendum before it was run. The first group comprised the comparison of MRlap and IVW on a common scale, minimum detectable effects at 80% power, variant-level and leave-one-out analyses, and the I²GX statistic for MR-Egger [35]. The second group followed an internal review of the draft manuscript and comprised: (a) IVW estimates for the AF and paroxysmal tachycardia associations under three rules, namely no variant-level filter, the filter as run, and removal only of variants with significant evidence of the reverse direction (Steiger P < 0.05), with the proportion of variants that the filter as run would remove if the outcome effect were zero; (b) recomputation of the conditional F statistics, with the sampling correlation between exposures varied from −0.3 to 0.3 and with the Q statistic minimized; (c) intervals for the proportion mediated by simulation from the estimates, for the product method and for the difference between total and direct effects, with assumed correlations of 0 to 0.75 between the terms; (d) colocalization posteriors at p12 = 1 × 10⁻⁶ and 1 × 10⁻⁵; (e) effect-size ranks in the FinnGen comparison, including ranks among endpoints of similar case number or precision and after removal of duplicate definitions of the same diagnosis; and (f) a multivariable model with depression and anxiety as joint exposures. None of these changes a verdict under the plan.

A third group was added after the first complete draft, again with an addendum written before each computation. (g) P-wave duration. This measure belonged to the planned atrial and atrioventricular conduction class, but the initial data inventory examined a single source and recorded the measure as unavailable. A European-ancestry GWAS from UK Biobank (about 29,000 participants; the same study as the QRS data [36]) had been public before the plan was frozen. It was analysed with the methods of Sections 2.3 and 2.5. Its six tests for the main psychiatric traits were corrected together with the 42 tests of the cardiac-measure family; the q values already reported for those 42 were not rewritten. (h) QT in European ancestry. Heart-rate-corrected QT (QTc) and uncorrected QT from the same study were used to check whether the QT results depended on the multi-ancestry data. QTc was designated the main comparator before the files were opened. (i) Replication in UK Biobank. The depression GWAS that excludes UK Biobank (146 instruments, as used in the non-overlapping AF analysis) was paired with three UK Biobank outcomes from the Pan-UK Biobank release [37]: ICD-10 I47 paroxysmal tachycardia (3,974 cases; the main outcome), phecode 427.11 paroxysmal supraventricular tachycardia (2,895 cases; exploratory) and phecode 427.9 palpitations (4,620 cases; 384,657 controls). Palpitations is a symptom code and served as a comparator for care-seeking and detection; the estimates for palpitations and for paroxysmal tachycardia were not to be compared by a test, because both outcomes are drawn from the same participants. Exposure and outcome shared no cohort. All three outcomes had low heritability precision in the release (Z ≤ 2.1). The outcome samples were small (effective sample size about 16,000 for I47), and under these conditions variant-level Steiger filtering would remove about 41% of the instruments even if depression had no effect. The unfiltered IVW estimate was therefore designated the main estimate before the outcome files were opened, and the estimates under the other two rules are reported beside it. Replication was defined in advance as an estimate in the direction of the FinnGen result with P < 0.05 and the same direction under all three rules. No GWAS without UK Biobank was available for anxiety or PTSD. These analyses belong to no multiple-testing family.

### 2.10. Deviations from the plan

A first run of the FinnGen comparison was discarded: the FinnGen variant interface returns effect sizes only for endpoints with P < 0.05, which inflated every estimate. The comparison was rerun from the complete summary statistics, with the endpoint list and instruments unchanged. The code that turns the mediation estimates into verdicts initially read a weak all-layer model as evidence that the effect was explained; this contradicted the plan and was corrected, without any change to the estimates. The exploratory instrument-clustering analysis (H9d, MR-Clust) was not carried out. The replication of H12a in brain-region data (H12b) was conditional on H12a being supported and was therefore not run.

Correction of an error in the QT data. In the deposited QT file the effect-allele and other-allele columns are exchanged relative to the effect sizes and allele frequencies, and our processing had taken the labels as given. The error came to light when the multi-ancestry QT data showed a genetic correlation of −0.73 with European-ancestry QTc. It was confirmed against reference-panel allele frequencies (correlation −0.99 between the frequency in the file and that of the labelled effect allele) and at known QT loci. All 63 processed data sets were then audited in the same way, and no other file was affected. Every analysis involving QT was rerun from a corrected file: MR, genetic correlation, and the multivariable models that contained QT. Palindromic variants had been oriented by allele frequency and not by label, so the original MR estimates had mixed correctly and incorrectly oriented instruments (about 11% were palindromic), and the corrected estimates differ in size as well as in sign. Genetic correlations changed in sign only. No verdict changed and no q value in the affected families crossed 0.05. The values reported here are the corrected ones; estimates before and after correction are in Table S15. The genetic-correlation table deposited with the first phase of the project carries the uncorrected sign for QT.

### 2.11. Software

Analyses used R 4.6.1 with TwoSampleMR 0.7.13, MRPRESSO, MRlap 0.0.3.3, cause 1.2.0, GenomicSEM 0.0.5 and coloc 5.2.3, PLINK 1.9 and Python 3.11. Claude (Anthropic; Claude Opus 5.5) was used, under the authors’ direction, to write and test analysis code on synthetic data and to write the R code that produced the figures and supplementary tables. The prompts described each analysis step as specified in the analysis plan and its addenda, and the figure layout, colours and fonts. Y.W. ran all analyses on the real data; the authors checked the code, the results and the references and take full responsibility for the content.

## 3. Results

### 3.1. Liability to depression and anxiety is associated with atrial fibrillation and paroxysmal tachycardia

The positive controls behaved as expected (body mass index and AF, OR 1.60 per SD; systolic blood pressure and AF, OR 1.03 per mmHg). Five associations between psychiatric liability and arrhythmia met all four MR criteria (Figure 2a; Table 1). They differ in the strength of the evidence, and we take them in turn.

**Figure 2.**
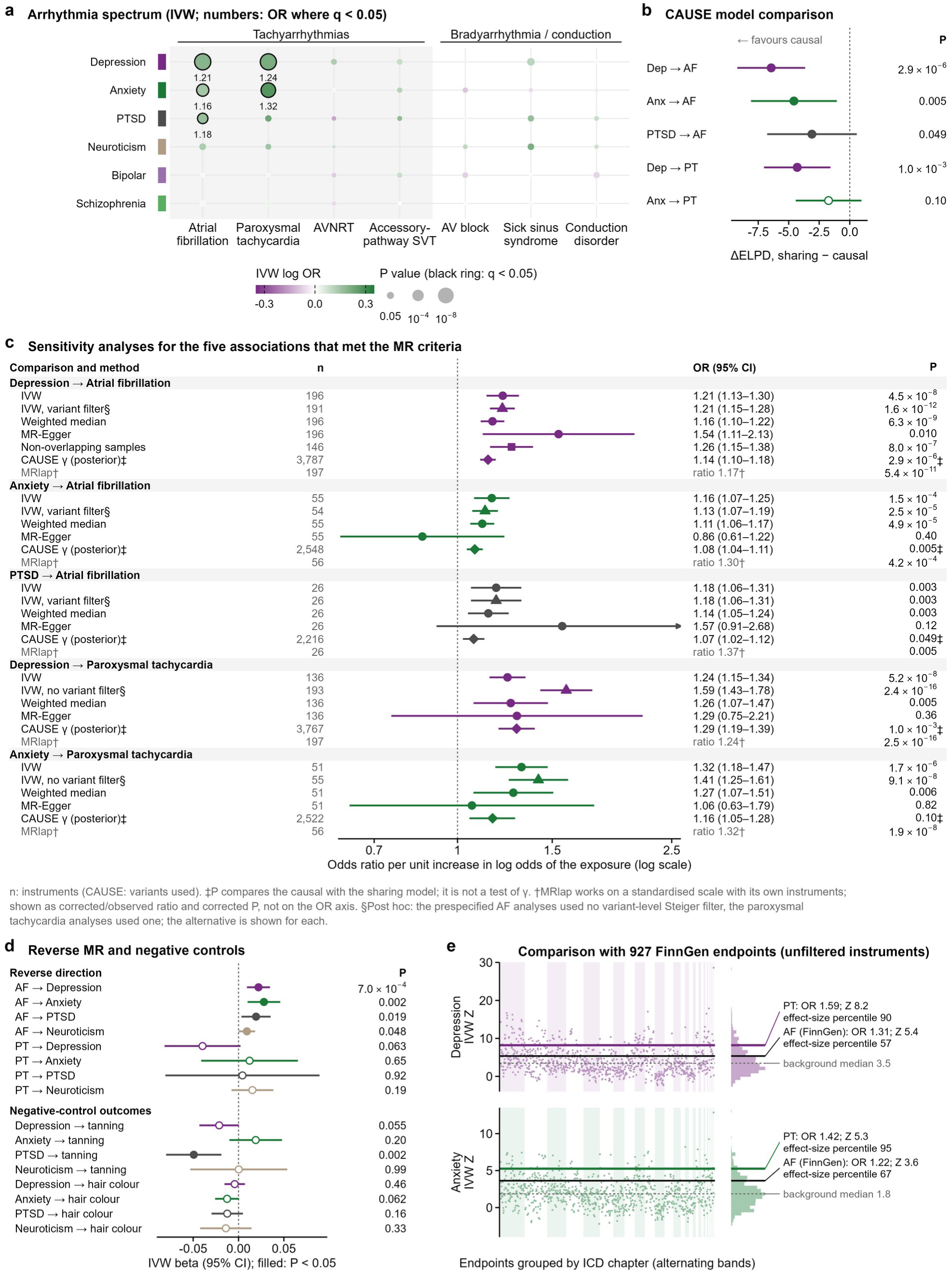
Psychiatric liability and the arrhythmia spectrum. (a) IVW estimates for six psychiatric exposures and seven arrhythmia outcomes; colour shows the effect (log OR), dot area shows −log10 P, and a black ring marks q < 0.05. (b) CAUSE comparison of the sharing and causal models for the five associations that met the MR criteria; P is for the model comparison. (c) Sensitivity estimates for the five associations, as ORs per unit increase in log odds of the exposure with 95% confidence intervals. ‡ The CAUSE row shows the posterior median and 95% credible interval of the causal effect; its P compares the two models and is not a test of this parameter. † MRlap is shown as the ratio of the corrected to the uncorrected estimate with the corrected P value and is not placed on the OR axis. § Post hoc: the prespecified AF analyses used no variant-level Steiger filter and the paroxysmal tachycardia analyses used one; the alternative is shown for each (Table S12). MR-Egger not interpreted (I²GX < 0.6; Table S11c). (d) Reverse MR (exploratory) and negative-control outcomes. (e) Descriptive comparison with 927 FinnGen endpoints, estimated with the same instruments and no variant-level filter: IVW Z statistics by endpoint, with the OR, Z and effect-size percentile of the FinnGen AF and paroxysmal tachycardia (PT) endpoints.

**Table 1.** Associations between psychiatric liability and arrhythmia that met the prespecified MR criteria.

| **Association** | **Set** | **Variants** | **IVW OR (95% CI)** | **P** | **q** | **WM OR** | **MRlap P** | **CAUSE P** | **Alternative filter OR** |
|---|---|---|---|---|---|---|---|---|---|
| Depression → AF | A | 196 | 1.21 (1.13–1.30) | 4.5 × 10<sup>−8</sup> | 5.3 × 10<sup>−7</sup> | 1.16 | 5.4 × 10<sup>−11</sup> | 2.9 × 10<sup>−6</sup> | 1.21 |
| Anxiety → AF | A | 55 | 1.16 (1.07–1.25) | 1.5 × 10<sup>−4</sup> | 9.2 × 10<sup>−4</sup> | 1.11 | 4.2 × 10<sup>−4</sup> | 0.005 | 1.13 |
| PTSD → AF | A | 26 | 1.18 (1.06–1.31) | 0.0026 | 0.011 | 1.14 | 0.0047 | 0.049 | 1.18 |
| Depression → PT | B | 136 | 1.24 (1.15–1.34) | 5.2 × 10<sup>−8</sup> | 3.7 × 10<sup>−7</sup> | 1.26 | < 0.001 | 0.001 | 1.59 |
| Anxiety → PT | B | 51 | 1.32 (1.18–1.47) | 1.7 × 10<sup>−6</sup> | 5.9 × 10<sup>−6</sup> | 1.27 | < 0.001 | 0.10 | 1.41 |

PT, paroxysmal tachycardia (FinnGen I47; supraventricular and ventricular combined). ORs are per unit increase in the log odds of the exposure. Set A: first analyses of the project, known before the plan of the present phase; forward family of 12 tests; no variant-level Steiger filter. Set B: prespecified in the present phase; arrhythmia family of 14 tests; variant-level Steiger filter. q, Benjamini–Hochberg within the family. WM, weighted median. MRlap P, P value after MRlap correction. CAUSE P, one-sided P for the causal model against the sharing model. Alternative filter (post hoc): with the variant-level filter for set A, without it for set B (Table S12). The evidence differs between rows: the depression–AF estimate was also reproduced in non-overlapping samples; for anxiety–PT, CAUSE did not separate the models; for PTSD–AF, the instruments were associated with a negative-control outcome. Full results in Tables S2–S4, S11 and S12.

Depression and AF. This association (OR 1.21, 95% CI 1.13–1.30) was known from the earlier phase and has the most consistent support. The estimate was similar when the samples did not overlap (depression GWAS without UK Biobank, AF in UK Biobank only: OR 1.26, 1.15–1.38), with variant-level filtering (1.21, 1.15–1.28), in the weighted median and after MRlap correction, and CAUSE favoured the causal model (P = 2.9 × 10⁻⁶).

Anxiety and AF. The estimate (OR 1.16, 1.07–1.25) was supported by the weighted median, MRlap and CAUSE (P = 0.005). With variant-level filtering it was 1.13 (1.07–1.19). The non-overlapping analysis was available only for depression and does not extend to anxiety.

Depression and paroxysmal tachycardia. The prespecified estimate was OR 1.24 (1.15–1.34), based on 136 of 193 harmonized instruments after variant-level Steiger filtering. Without the filter the estimate was 1.59 (1.43–1.78), and when only the two variants with significant evidence of the reverse direction were removed it was 1.56 (Table S12). The 57 variants removed by the filter had larger associations with the outcome than those retained (median absolute Z 1.9 against 0.5), and after filtering the instruments were less heterogeneous than chance would produce (Cochran Q 61 on 135 degrees of freedom). The filter would be expected to remove 17% of these instruments if depression had no effect on the outcome at all, because the outcome GWAS is far smaller than the exposure GWAS; it removed 30%. The direction of the association is therefore stable, its size is not, and the prespecified estimate is the smaller of the plausible values. The FinnGen endpoint combines supraventricular and ventricular tachycardia.

Anxiety and paroxysmal tachycardia. The prespecified estimate was OR 1.32 (1.18–1.47) and the unfiltered estimate 1.41 (1.25–1.61). CAUSE did not separate the causal from the shared-genetics model (P = 0.10; Table S3a).

Replication of depression and paroxysmal tachycardia in UK Biobank (post hoc). The three outcomes were taken from the Pan-UK Biobank release as defined there: ICD-10 I47 paroxysmal tachycardia (3,974 cases, 416,557 controls), phecode 427.11 paroxysmal supraventricular tachycardia (2,895 cases, 384,657 controls) and phecode 427.9 palpitations (4,620 cases, 384,657 controls); the source records behind the phecodes were not examined here. Table 2 gives the estimates under three instrument rules. With the 146 instruments from the depression GWAS that excludes UK Biobank and no variant-level filter (R0, the rule fixed for this analysis before the outcome files were opened), liability to depression was associated with paroxysmal tachycardia (OR 1.42, 1.19–1.69; P = 8 × 10⁻⁵). The weighted median was similar (1.43) and there was no excess heterogeneity. The predefined criterion for replication was met. The confidence interval includes both FinnGen estimates (1.24 and 1.59), so the analysis does not settle the size of the association. With the variant-level filter applied in the discovery analyses (R1) the estimate was 1.01 (0.91–1.12). That filter removed 40% of the instruments, about as many as it would remove (41%) if depression had no effect on the outcome, and the instruments it removed were similar in strength to those it kept (mean F 40 and 43). When only variants with significant evidence of the reverse direction were removed (R2), the estimate was 1.38 (1.17–1.64). The data therefore do not show whether the unfiltered estimate carries bias from instruments that act mainly on the outcome, or whether the filter, by selecting on noise in a small outcome sample, discards valid instruments and the effect with them; both readings are compatible with Table 2, and the replication rests on the unfiltered analysis fixed in advance. Applied to the FinnGen endpoint, the same instruments gave 1.52 (1.36–1.71) without the filter and 1.24 (1.14–1.36) with it, close to the main analysis. For paroxysmal supraventricular tachycardia the unfiltered estimate was 1.53 (1.25–1.87); its cases are a subset of the I47 cases and the two outcomes share controls, so this does not show specificity to supraventricular forms. For palpitations the unfiltered estimate was 1.58 (1.29–1.93), with heterogeneity between instruments (Cochran Q, P = 6 × 10⁻⁴), and 1.16 (1.03–1.30) after filtering. The estimates for palpitations and for paroxysmal tachycardia were not compared by a test, because both outcomes are drawn from the same participants. Liability to depression was associated with a symptom code about as strongly as with the diagnosis of paroxysmal tachycardia; whether this reflects symptom perception, care-seeking or the diagnostic process is not tested here (Table S16).

**Table 2.**
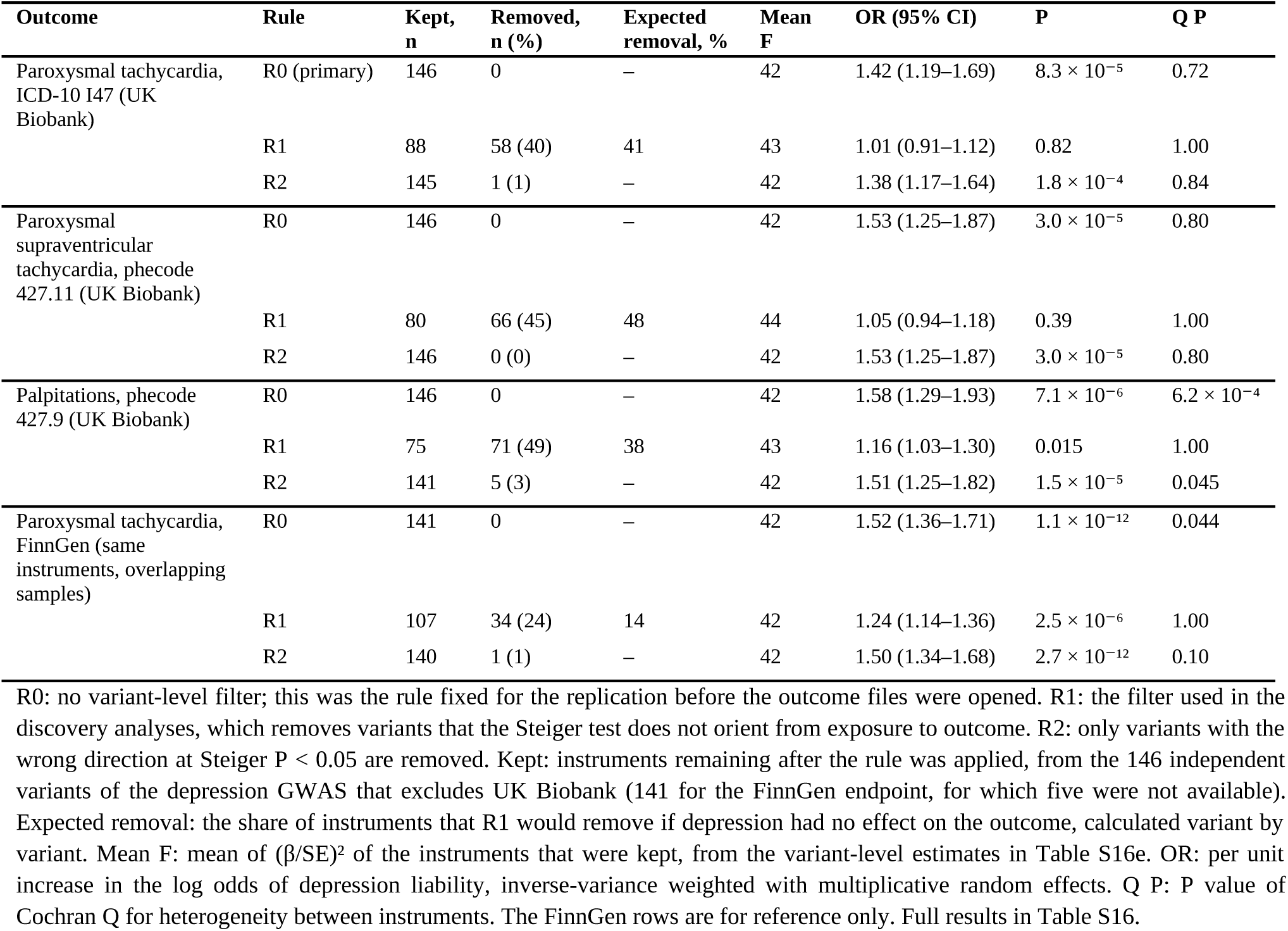
Depression liability and arrhythmia outcomes under three instrument rules (UK Biobank replication, post hoc).

| **Outcome** | **Rule** | **Kept, n** | **Removed, n (%)** | **Expected removal, %** | **Mean F** | **OR (95% CI)** | **P** | **Q P** |
|---|---|---|---|---|---|---|---|---|
| Paroxysmal tachycardia, ICD-10 I47 (UK Biobank) | R0 (primary) | 146 | 0 | – | 42 | 1.42 (1.19–1.69) | 8.3 × 10<sup>−5</sup> | 0.72 |
|  | R1 | 88 | 58 (40) | 41 | 43 | 1.01 (0.91–1.12) | 0.82 | 1.00 |
|  | R2 | 145 | 1 (1) | – | 42 | 1.38 (1.17–1.64) | 1.8 × 10<sup>−4</sup> | 0.84 |
| Paroxysmal supraventricular tachycardia, phecode 427.11 (UK Biobank) | R0 | 146 | 0 | – | 42 | 1.53 (1.25–1.87) | 3.0 × 10<sup>−5</sup> | 0.80 |
|  | R1 | 80 | 66 (45) | 48 | 44 | 1.05 (0.94–1.18) | 0.39 | 1.00 |
|  | R2 | 146 | 0 (0) | – | 42 | 1.53 (1.25–1.87) | 3.0 × 10<sup>−5</sup> | 0.80 |
| Palpitations, phecode 427.9 (UK Biobank) | R0 | 146 | 0 | – | 42 | 1.58 (1.29–1.93) | 7.1 × 10<sup>−6</sup> | 6.2 × 10<sup>−4</sup> |
|  | R1 | 75 | 71 (49) | 38 | 43 | 1.16 (1.03–1.30) | 0.015 | 1.00 |
|  | R2 | 141 | 5 (3) | – | 42 | 1.51 (1.25–1.82) | 1.5 × 10<sup>−5</sup> | 0.045 |
| Paroxysmal tachycardia, FinnGen (same instruments, overlapping samples) | R0 | 141 | 0 | – | 42 | 1.52 (1.36–1.71) | 1.1 × 10<sup>−12</sup> | 0.044 |
|  | R1 | 107 | 34 (24) | 14 | 42 | 1.24 (1.14–1.36) | 2.5 × 10<sup>−6</sup> | 1.00 |
|  | R2 | 140 | 1 (1) | – | 42 | 1.50 (1.34–1.68) | 2.7 × 10<sup>−12</sup> | 0.10 |

R0: no variant-level filter; this was the rule fixed for the replication before the outcome files were opened. R1: the filter used in the discovery analyses, which removes variants that the Steiger test does not orient from exposure to outcome. R2: only variants with the wrong direction at Steiger P < 0.05 are removed. Kept: instruments remaining after the rule was applied, from the 146 independent variants of the depression GWAS that excludes UK Biobank (141 for the FinnGen endpoint, for which five were not available). Expected removal: the share of instruments that R1 would remove if depression had no effect on the outcome, calculated variant by variant. Mean F: mean of (β/SE)<sup>2</sup> of the instruments that were kept, from the variant-level estimates in Table S16e. OR: per unit increase in the log odds of depression liability, inverse-variance weighted with multiplicative random effects. Q P: P value of Cochran Q for heterogeneity between instruments. The FinnGen rows are for reference only. Full results in Table S16.

PTSD and AF. Liability to PTSD was associated with AF (OR 1.18, 1.06–1.31; q = 0.011), and we report this association separately because the evidence for it is weaker. Of the eight negative-control tests, one was significant: PTSD liability was associated with ease of skin tanning (β = −0.049, P = 0.0015), which survives correction for eight tests. Tanning cannot plausibly be caused by PTSD liability, so the association indicates residual population structure or another bias in the PTSD instruments [28]. PTSD also had the fewest instruments (26) and the weakest support from CAUSE (P = 0.049).

Associations that did not meet the criteria. For PTSD and paroxysmal tachycardia the prespecified estimate was not significant (OR 1.26, 0.97–1.63; q = 0.18); without the filter it was 1.56 (1.22–1.99). Under the plan this association does not meet the criteria, and we note only that it is sensitive to the same filtering rule. Neuroticism was not associated with any arrhythmia after correction (AF: OR 1.14, 1.00–1.29; q = 0.12), and neither were bipolar disorder or schizophrenia (all q ≥ 0.40; Table S2c). For depression, the ORs were 0.98 (0.89–1.07) for atrioventricular block, 1.01 (0.93–1.10) for conduction disorders and 1.12 (1.02–1.23; q = 0.24) for sick sinus syndrome. The first two intervals lie close to the null; in FinnGen without variant filtering the corresponding estimates were 0.93 (0.81–1.07) and 1.09 (0.98–1.21). The estimate for sick sinus syndrome is positive, does not survive correction, and comes from an outcome with limited power (minimum detectable OR 1.14 at 80% power). We did not test the difference between outcomes, which would require the covariance between estimates that share samples, and we do not claim that the associations are specific to tachyarrhythmias. The evidence is concentrated on AF and paroxysmal tachycardia. The two supraventricular subtypes showed no association, with wide confidence intervals. Depression and anxiety were analysed in separate univariable models, and the results do not establish independent contributions of the two. In a post hoc multivariable model with both as exposures the variant effects on the two were correlated at 0.83 and the conditional F statistics were 2.2–3.3, so the available instruments cannot separate them and the estimates are not interpreted (Table S8h).

Other sensitivity analyses. After MRlap correction all five estimates kept their direction and significance, with corrected estimates 1.17 to 1.37 times the uncorrected ones (Figure 2c). On a common scale, MRlap and IVW estimates agreed within one standard error for 59 of 60 exposure–outcome pairs with at least ten instruments (Table S3b). No single variant drove any of the five associations: every leave-one-out estimate remained significant (Figures S4–S6; Table S11a,b). MR-Egger estimates are listed but not interpreted. In all five associations I²GX was below 0.6 (weighted 0.00–0.40; Table S11c). The instruments were individually strong (mean F 37–45) but their effects on the exposure were of similar size, and under this condition both the MR-Egger slope and its intercept are unreliable[35,38]. This applies to the negative slope for anxiety and AF (OR 0.86, 0.61–1.22) and equally to the non-significant intercepts, which we do not take as evidence against pleiotropy.

Comparison with other diseases. Liability to depression and anxiety was associated with most diagnoses in FinnGen: across the 927 comparison endpoints the median IVW estimate was itself positive (log OR 0.23 for depression and 0.15 for anxiety; Figure 2e; Table S4a–c). By effect size, the FinnGen AF endpoint lay near the middle of this distribution (57th percentile for depression, OR 1.31; 67th for anxiety, OR 1.22), and paroxysmal tachycardia lay in the upper part (90th percentile for depression, OR 1.59; 95th for anxiety, OR 1.42). The positions were similar among endpoints with a comparable number of cases (89th and 97th percentiles for paroxysmal tachycardia) and did not change when duplicate definitions of the same diagnosis were removed (Table S4d). By Z statistic, 13% and 6% of endpoints exceeded paroxysmal tachycardia and 30% and 19% exceeded AF. The two arrhythmias thus occupy different positions: the estimate for AF is typical of the effects of these liabilities on disease, and that for paroxysmal tachycardia is larger than most but not beyond the range of other diagnoses.

Reverse direction. AF liability showed small nominal associations with depression (OR 1.02, P = 7 × 10⁻⁴), anxiety (1.03, P = 0.002) and PTSD (1.02, P = 0.019), none supported by the weighted median (Figure 2d; Table S2a). Two reverse associations involving the stress traits passed correction (paroxysmal tachycardia with reaction to severe stress, both from FinnGen and based on six instruments; AF with stressful life events); both are exploratory.

### 3.2. Genetic correlation with resting heart rate without a detectable MR effect on the measured cardiac traits

Depression, PTSD, anxiety and reaction to severe stress were positively correlated with resting heart rate (genetic correlations 0.11–0.14, all q < 0.01; Figure 3a; Table S5a). The autonomic class therefore met the H9a criterion, and it was the only class to do so (Table S5c). Correlations with heart rate variability were negative for depression, PTSD and anxiety (about −0.10) but not significant after correction (q = 0.14–0.16), and no other correlation with a cardiac measure met the criterion. Genetic correlations with paroxysmal tachycardia were larger (0.23–0.38) than those with AF (0.06–0.13). For depression, anxiety and PTSD, correlations with atrioventricular block and conduction disorders were also positive (0.10–0.20).

**Figure 3.**
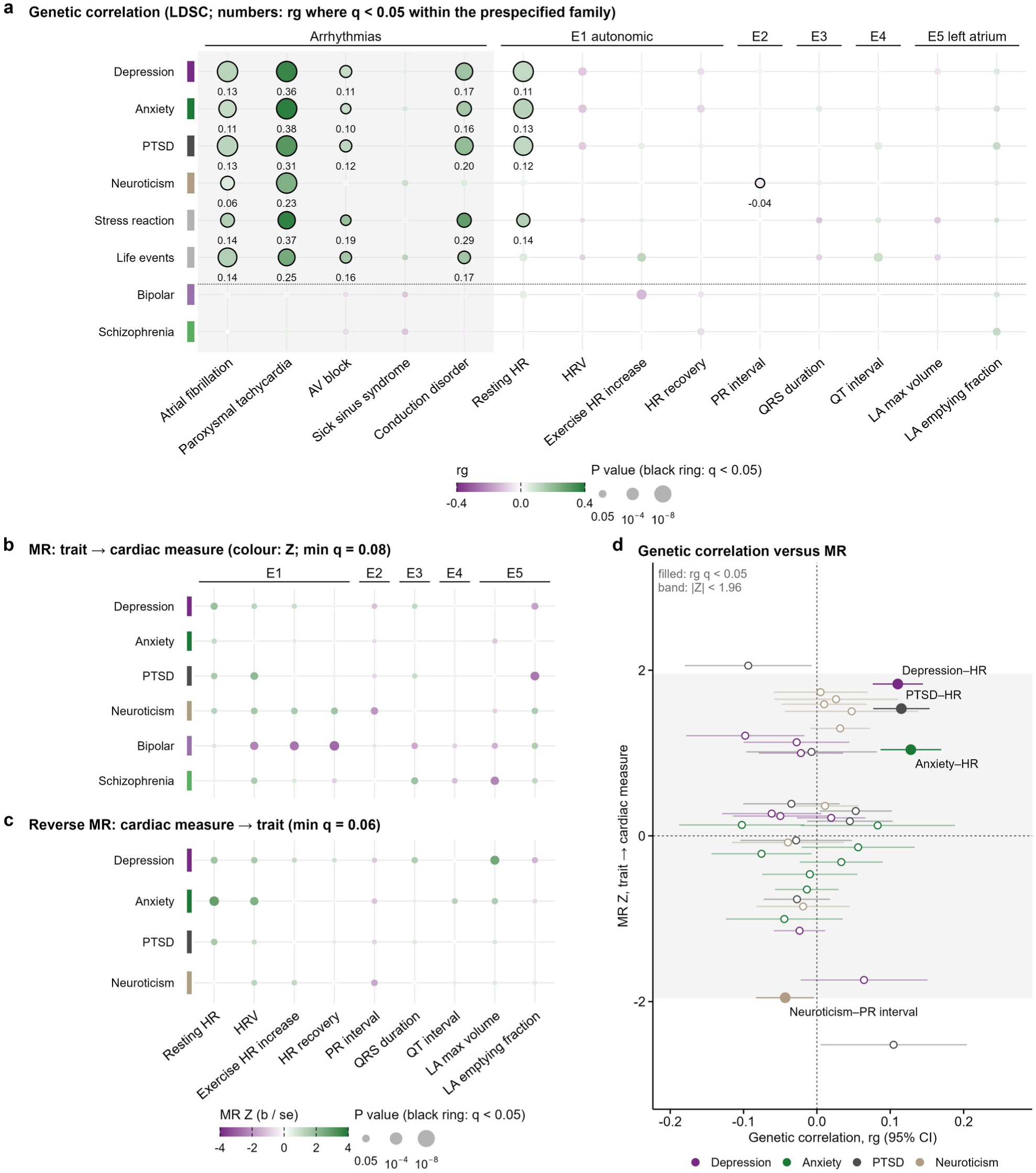
Genetic correlation and MR for the measured cardiac traits. (a) Genetic correlations between psychiatric traits and arrhythmias or cardiac measures; encoding as in Figure 2a, with colour showing the genetic correlation. (b) MR estimates of psychiatric liability on the nine cardiac measures. (c) Reverse MR. (d) Genetic correlation plotted against the MR Z statistic for the same pairs. HRV, heart rate variability; HR recovery, heart rate recovery at 10 s; LA, left atrial.

MR did not detect an effect of depression, anxiety, PTSD or neuroticism on any of the nine cardiac measures (minimum q = 0.08; Figure 3b; Tables S2a–c), and bipolar disorder and schizophrenia likewise had none (minimum q = 0.13). No estimate would pass correction without variant-level filtering either (Table S3b). In the reverse direction no cardiac measure affected a psychiatric trait (minimum q = 0.06; Figure 3c).

Table S10b gives each estimate in the units of the outcome GWAS per unit increase in the log odds of the exposure. For depression the estimates were 0.50 beats per minute for resting heart rate (95% CI −0.03 to 1.02), −0.43 ms for the PR interval (−1.16 to 0.30) and 0.07 ms for the QT interval (−0.60 to 0.75). The corresponding minimum detectable effects at 80% power and α = 0.05 were 0.76 beats per minute, 1.04 ms and 0.96 ms (1.03, 1.41 and 1.30 after Bonferroni correction for 16 tests). The analyses were less precise for anxiety (0.74 beats per minute, 1.39 ms and 1.31 ms) and PTSD (1.08 beats per minute, 1.92 ms and 2.66 ms). The other six measures are in the standardized units of their source files and are listed in Table S10b. These limits describe what the analyses could detect; they are not thresholds of clinical equivalence, and we do not convert them to the liability scale, which would require assumptions about population prevalence. Effects smaller than these limits cannot be ruled out.

P-wave duration and QT in European ancestry (post hoc; Table S14). P-wave duration passed the power threshold narrowly (heritability Z = 4.0). It was not genetically correlated with any of the six main psychiatric traits (all q ≥ 0.43), so the atrial and atrioventricular conduction class remained unsupported under H9a. MR detected no effect of any psychiatric trait on it (all q ≥ 0.44); for depression the estimate was 0.002 (95% CI −0.051 to 0.055) in the units of the source file, with a minimum detectable effect of 0.076. With the six added tests, the q value of one pair that is not interpreted (stressful life events and heart rate variability, two instruments) moved from 0.047 to 0.054; no verdict changed. In European-ancestry data none of the eight psychiatric exposures had an effect on QTc (all q ≥ 0.49) or on uncorrected QT (all q ≥ 0.76), in agreement with the multi-ancestry analysis but with lower precision. The multi-ancestry QT data were genetically correlated with European-ancestry QTc (0.73) and QT (0.65).

### 3.3. Shared loci: colocalization with risk factors, and one locus with cardiac eQTL support

Of the 47 shared loci, 14 met the risk-factor criterion (Figure 4a–c; Tables S6a,d). These loci colocalized with blood pressure, body mass index, lipids, type 2 diabetes, C-reactive protein, smoking or alcohol intake; relaxing the significance threshold for the risk-factor trait added three more. One of the 14, rs174593 at *FADS1/FADS2*, also met the cardiac eQTL criterion: in the depression–heart rate and anxiety–heart rate rows, *FADS1* expression in left ventricle and *FADS2* expression in atrial appendage colocalized with both traits (for example, depression–heart rate with left ventricular *FADS1*: PP.H4 0.96 and 0.90; Table S6e). Under the prespecified order this locus was classed as risk factor–metabolic, so the classification contains 14 risk factor–metabolic loci, none assigned to cardiac expression alone, and 33 undetermined. The cardiac eQTL evidence concerns a locus defined by resting heart rate and does not show that *FADS* genes mediate an effect on AF.

**Figure 4.**
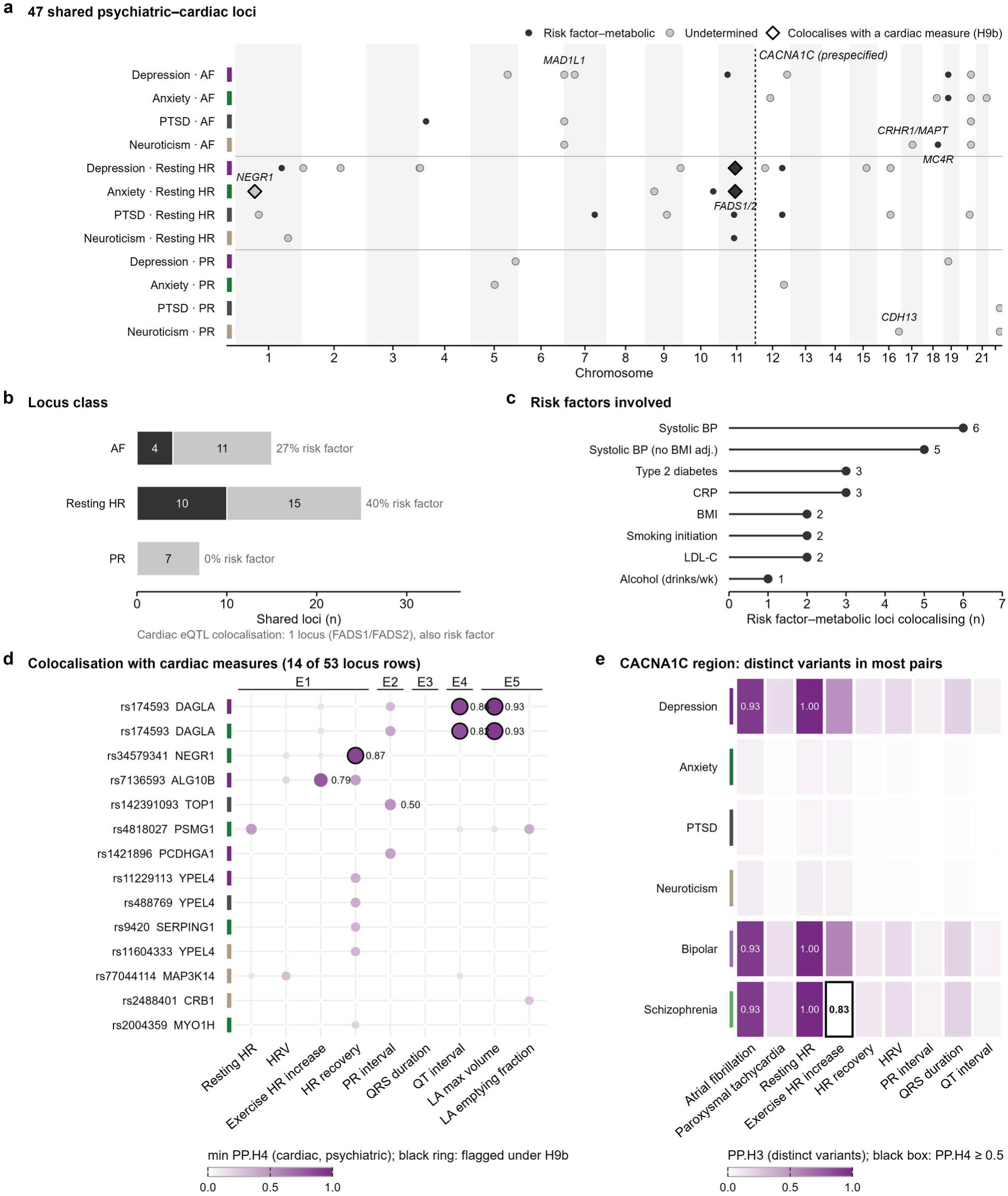
Shared loci. (a) Genomic positions of the 47 shared loci. (b) Prespecified class by defining cardiac trait; one risk factor–metabolic locus (*FADS1/FADS2*) also has cardiac eQTL colocalization. (c) Risk-factor traits with which the 14 risk factor–metabolic loci colocalize. (d) Colocalization of the shared loci with cardiac measures; the rows flagged under H9b are marked. (e) The *CACNA1C* region. PP.H3 and PP.H4 are the posterior probabilities of distinct and shared causal variants; the red box marks the one pair with PP.H4 ≥ 0.8.

Three of the 53 locus rows, corresponding to two of the 47 loci, were flagged as carrying an electrophysiological feature (Figure 4d; Table S6b). These were rs34579341 near *NEGR1* (anxiety–heart rate locus; heart rate recovery) and rs174593 at *FADS1/FADS2* (depression–heart rate and anxiety–heart rate loci; QT interval and maximum left atrial volume). The flags held at p12 = 1 × 10⁻⁵ but not at 1 × 10⁻⁶, where the smaller of the two posterior probabilities fell to 0.48–0.71 (Table S7c). At the loci that had driven a nominal association between depression and sick sinus syndrome in the earlier phase, depression and sick sinus syndrome did not colocalize (PP.H4 < 0.08; Figure S2; Table S6c).

At *CACNA1C*, the 112 pairs divided as follows (Figure 4e; Figure S1; Table S7a). Six pairs supported distinct variants: depression, bipolar disorder and schizophrenia, each with AF and with resting heart rate (PP.H3 ≥ 0.93). One pair supported a shared variant: schizophrenia and heart rate increase during exercise (PP.H4 = 0.83). The other 105 pairs were inconclusive, so for most pairs the data neither support nor exclude a shared variant. The shared-variant call was inconclusive at p12 = 1 × 10⁻⁶ (Table S7c), and *CACNA1C* expression in heart or brain did not colocalize with either trait (Table S7b). We report this as a description of the locus and draw no mechanistic conclusion from it.

In the cell-type analysis, no cardiac trait showed stronger association for genes expressed in autonomic-related neuron types (all q ≥ 0.66), so H11a was not supported. One psychiatric phenotype did: reaction to severe stress and adjustment disorders (q = 0.012; Table S9a). Genes at the shared loci were no more specific to these neuron types (H12a, P = 0.78) or to pacemaker–conduction cells (H12c, P = 0.22) than matched random genes (Table S9b). The negative results therefore concern the cardiac traits and the shared-locus gene set, not the psychiatric phenotypes.

### 3.4. Mediation: an indirect effect through smoking initiation, and unresolved joint models

Psychiatric liability affected several risk factors but none of the measured cardiac traits (Figure 5a; Table S8a,b). Liability to depression increased smoking initiation, insomnia, body mass index, type 2 diabetes, C-reactive protein and alcohol intake; anxiety increased smoking initiation and insomnia; PTSD increased all of these except alcohol intake. None of the three affected systolic blood pressure or LDL cholesterol.

**Figure 5.**
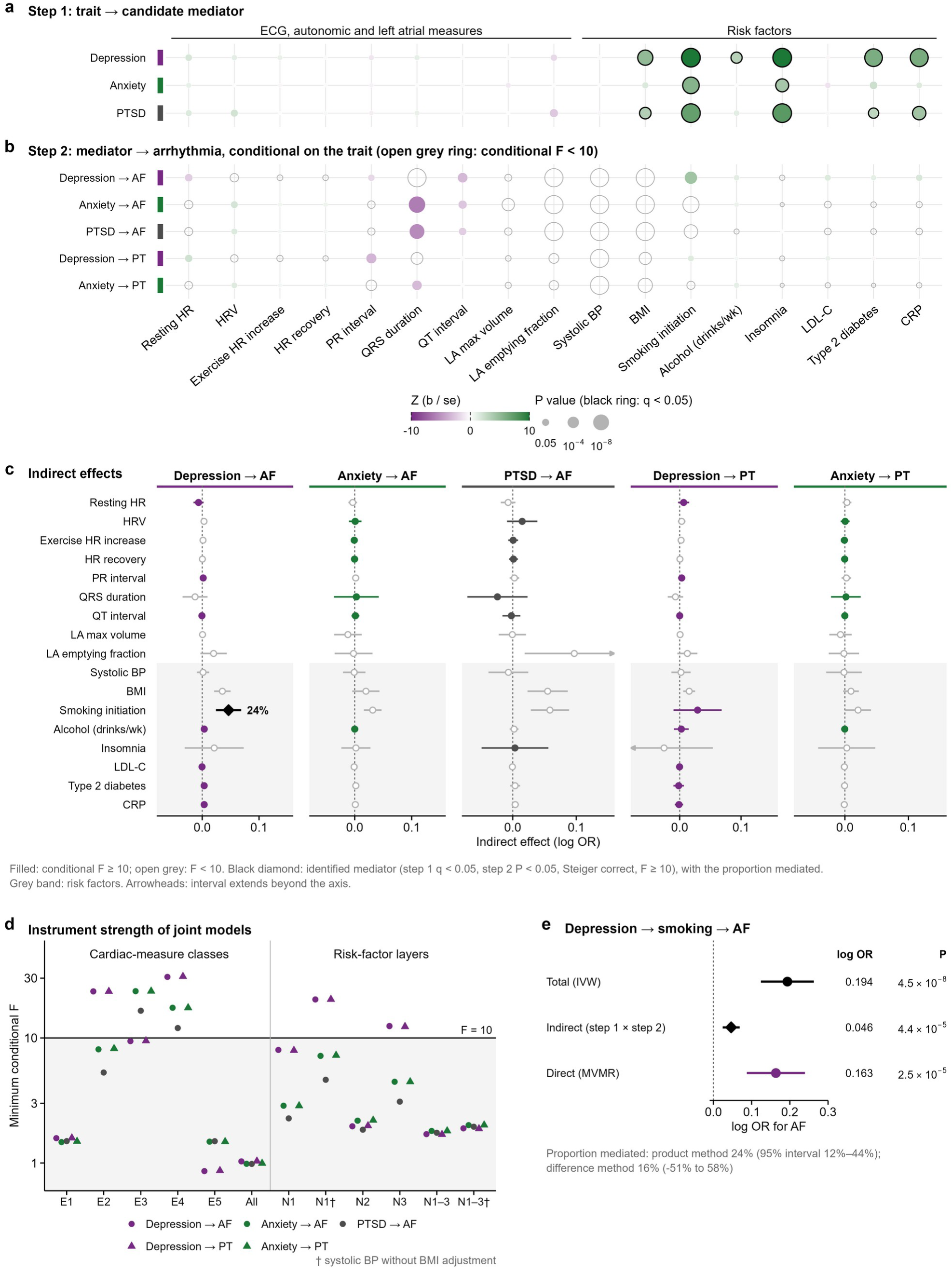
Mediation. (a) Step 1: effects of psychiatric liability on candidate mediators. (b) Step 2: effects of mediators on the outcome, with the exposure in the model. (c) Indirect effects. (d) Minimum conditional F statistics of the multivariable models; models below 10 were not interpreted. (e) Depression, smoking initiation and AF: total effect from univariable IVW (196 variants), indirect effect as the product of step 1 and step 2, and direct effect from the multivariable model with smoking (273 variants). The three estimates come from different instrument sets and models; the proportion is given by the product method with its simulated 95% interval and by the difference method (Table S8f).

Only one trait met all criteria for a mediator: smoking initiation, for depression and AF (Figure 5b,c,e). The indirect effect was a log OR of 0.046 (95% CI 0.024–0.069), which is 24% of the total effect of 0.194 estimated by univariable IVW. Simulation from the three estimates gave a 95% interval of 12–44% for this proportion when the terms were treated as independent, and 16–33% when the indirect and total effects were assumed to be strongly correlated (Table S8f). The direct effect of depression in the multivariable model with smoking was 0.163 (OR 1.18, 1.09–1.27; P = 2.5 × 10⁻⁵; 273 variants). The difference between the total and direct effects is 16% of the total, with an interval that includes zero (−51% to 58%). The two proportions come from different instrument sets and models, and for a binary outcome they need not agree; we therefore give the indirect effect and its interval as the main result and the 24% as an approximate point estimate. The conditional F statistics for depression and smoking were 17.3 and 17.2. They remained above 10 across the range of assumed sampling correlation between the two exposures (14.1–22.4) and when Q was minimized (14.0; Table S8g), so the identification stands under the plan.

The product of coefficients for smoking was of similar size for anxiety and for PTSD with AF, and for body mass index with depression and AF, but in these models the conditional F of the psychiatric exposure was below 10 (4.0–8.2) and the traits were not counted as mediators.

The broader mediation hypotheses could not be settled. None of the nine cardiac measures was affected by psychiatric liability in the first step, so none was identified as a mediator; with all nine in the model the instruments were weak, and H9c was recorded as uncertain for all five associations. This is an absence of evidence for mediation through the measured cardiac traits, not evidence that such mediation is absent. For H10, every model containing all three risk-factor layers had a conditional F below 10 (1.7–2.0) and was not interpreted (Figure 5d; Figure S3; Table S8c–e). The joint contribution of blood pressure, behaviour and metabolism therefore remains unknown. Figure 6b lists the verdict on every prespecified hypothesis.

**Figure 6.**
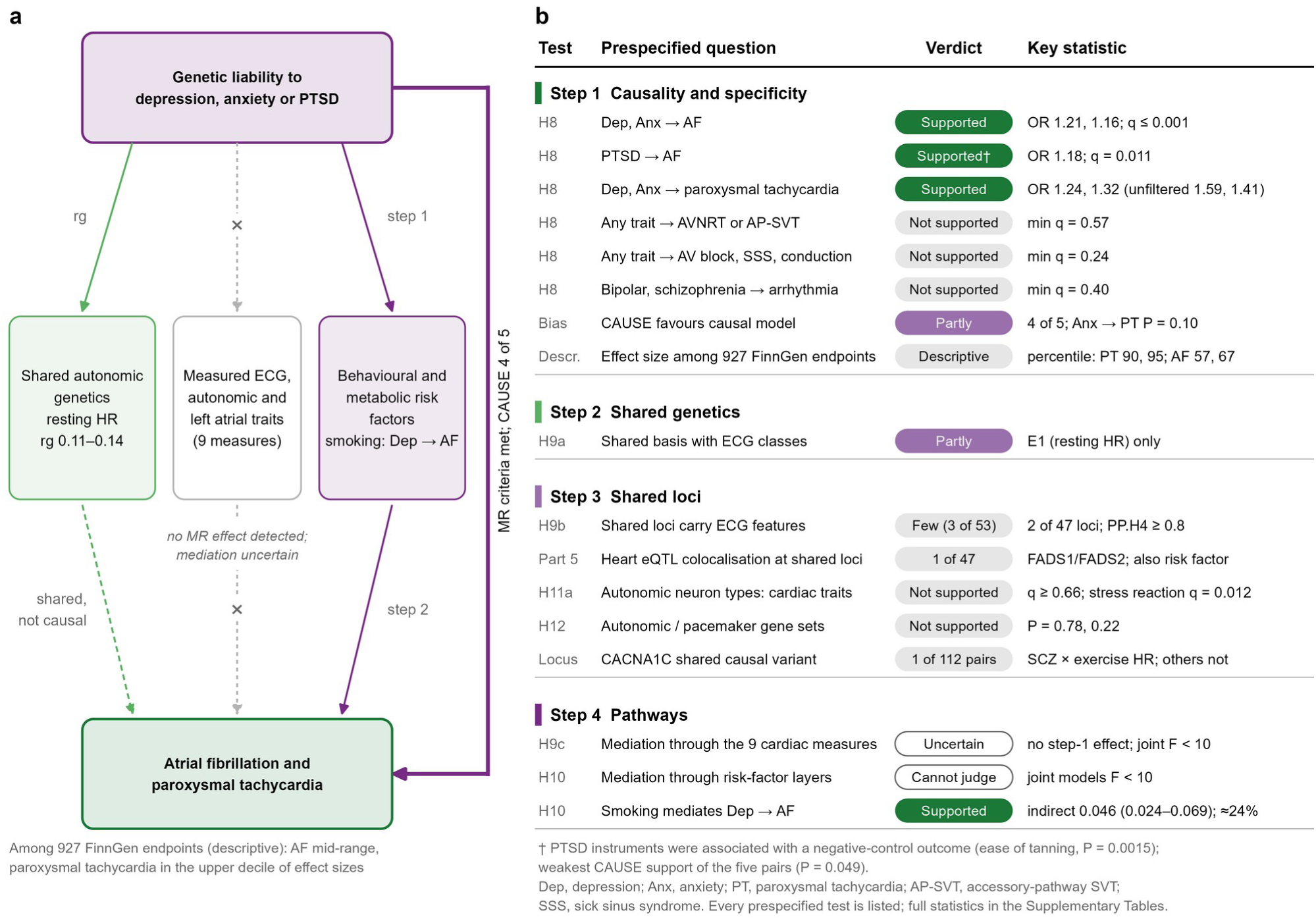
Summary. (a) Schematic of the results: liability to depression, anxiety or PTSD and its associations with AF and paroxysmal tachycardia; genetic correlation with resting heart rate; no MR effect detected on the nine measured cardiac traits, with mediation through them uncertain; and the indirect effect through smoking initiation for depression and AF. (b) Verdict on every prespecified hypothesis. † PTSD and AF is shown separately because of the negative-control association with tanning (P = 0.0015) and the weakest CAUSE support (P = 0.049). For H9b, cardiac eQTL colocalization and *CACNA1C* the cell gives a count. The comparison with FinnGen endpoints is descriptive.

## 4. Discussion

Genetic liability to depression and to anxiety was associated with higher odds of AF and of paroxysmal tachycardia. The association of depression with AF was the most consistent: it held in non-overlapping samples, after correction for weak instruments and sample overlap, in leave-one-out analysis and in a formal comparison with a shared-genetics model. The associations with paroxysmal tachycardia were consistent in direction but their size depended on how instruments were filtered. In UK Biobank, the prespecified unfiltered analysis replicated the association of depression with paroxysmal tachycardia in non-overlapping samples, but the estimate was null after variant-level filtering, and liability to depression was associated with a palpitations code about as strongly. The association of PTSD with AF was accompanied by a positive negative-control result. No association met the criteria for bradyarrhythmias or conduction disorders, although the estimate for sick sinus syndrome was imprecise. Psychiatric traits were genetically correlated with resting heart rate, but MR detected no effect on nine ECG, autonomic and left atrial measures, and mediation through these measures could not be established or excluded. Among candidate risk factors, smoking initiation carried an indirect effect of depression on AF.

These results are relevant to the study of physical comorbidity in psychiatric disorders. Comorbidity between depression or anxiety and AF is well documented, and the direction of the relationship matters for how it is followed up. The reverse MR estimates were small (ORs 1.02–1.03) and not supported by the weighted median, which makes reverse causation an unlikely explanation for the forward associations. They do not bear on the psychological consequences of living with AF, which arise after diagnosis and are not captured by genetic liability. In the comparison with 927 other FinnGen diagnoses, liability to depression was positively associated with most of them, and the estimate for AF was typical of this distribution. The association with AF is therefore best read as one part of the broad burden of physical disease that accompanies liability to depression and anxiety. Paroxysmal tachycardia stood higher in the distribution, at about the 90th percentile of effect sizes, which may indicate a closer relationship; the comparison is descriptive and the endpoints are correlated. The UK Biobank analysis adds a caution. Liability to depression was associated with a palpitations code about as strongly as with paroxysmal tachycardia (ORs 1.58 and 1.42 without filtering), and we did not test the difference between them. Three explanations, none tested here, would produce this pattern without a direct effect on the arrhythmia: depression may heighten the perception and reporting of palpitations; it may increase contact with health services, so that more arrhythmias are recorded; and people with palpitations are more often investigated with monitoring that captures a paroxysmal arrhythmia. Summary data cannot separate these from an effect on the arrhythmia itself. Data on healthcare use and monitoring, or a sample in which rhythm is recorded regardless of symptoms, would be needed.

Our results agree with earlier MR studies on depression and AF [3–5] For other arrhythmias a comparison with Su et al. is instructive, with the caution that both studies draw on FinnGen and are not independent. Su et al. used FinnGen release 12 and reported ORs of 1.21 for AF, 1.49 for paroxysmal tachycardia and 1.26 for atrioventricular block[3]. We used release 13 for the latter two outcomes, different depression instruments and, in the prespecified analysis, variant-level Steiger filtering. For paroxysmal tachycardia our filtered estimate was 1.24 and our unfiltered estimate 1.59, so the filtering rule accounts for much of the apparent difference between the studies. For atrioventricular block our estimate was close to the null with and without the filter (0.98 and 0.93), and the reason for the difference from their estimate is not identified; case definitions, release and instruments all differ, and a comparison with a common instrument set would be needed to resolve it. Zhou et al. identified hypertension and obesity as mediators of the effect of depression on AF [5]. In our data depression liability had no effect on systolic blood pressure, and body mass index could not be judged because its model had weak instruments; the phenotypes and instruments differ between the studies. Zhou et al. also tested smoking and did not find significant mediation, whereas we found an indirect effect through smoking initiation; our result has therefore not been replicated. Treur et al. linked schizophrenia liability to Brugada syndrome and to heart rate during activity [6]. We did not study Brugada syndrome and found no association of schizophrenia with the arrhythmias studied here; the one *CACNA1C* pair with a shared variant involved schizophrenia and the heart-rate response to exercise, but it was sensitive to the prior, and 105 of the 112 pairs were inconclusive; *CACNA1C* is a candidate for follow-up and not a finding.

The indirect effect through smoking initiation is the one pathway identified. People with depression smoke more, smoking is an established risk factor for AF, and the estimate is consistent with part of the association running through this behaviour. The proportion is a ratio on the log-odds scale under the assumptions of the two-step method, its interval is wide, and it should not be read as the share of AF cases that stopping smoking would prevent. The remaining direct effect was substantial. The joint models that would show how much of it is explained by blood pressure, adiposity, sleep and metabolic factors together had weak instruments and could not be interpreted.

The findings do not identify a mechanism. Two broad possibilities were considered when the study was planned: a lasting change in cardiac electrophysiology or structure, which would be expected to appear as effects on the measured cardiac traits, and pathways that leave these traits unchanged, such as behaviour, metabolic risk factors or the triggering of episodes by acute emotional states. The data are more informative about the first than the second. For depression, the analyses would have detected effects of about one beat per minute on resting heart rate or one millisecond on PR or QT interval per unit log odds of liability, and found none; smaller effects, effects on unmeasured traits, and effects in particular states remain possible. Phenotypes closer to the initiation of arrhythmia, such as atrial ectopy on ambulatory monitoring, have no public GWAS of adequate size (the largest we found had fewer than 5,000 participants) and were not analysed. Triggering was not tested. Genetic instruments index lifelong liability, and none of the cardiac GWAS measured the heart during emotional stress. The observation that negative emotion precedes episodes of AF and ventricular arrhythmia [1,2] motivates the hypothesis, and testing it requires a different design: ambulatory rhythm monitoring synchronized with repeated ratings of mood, in people with and without depression or anxiety, with episodes analysed in relation to the preceding emotional state.

For clinical readers, the results support attention to AF as a comorbidity of depression and anxiety and are compatible with the importance of smoking in this group. They do not support changes to treatment, screening for arrhythmia on the basis of psychiatric diagnosis, or estimates of preventable cases, and they do not show that treating depression or anxiety lowers the incidence of arrhythmia.

The study has several strengths. Hypotheses, decision rules and multiple-testing families were fixed before the data of this phase were examined, every script and result is logged, and null and uncertain verdicts are reported on the same footing as positive ones. Six psychiatric traits and the arrhythmia spectrum were analysed in one framework. The positive findings were challenged from several directions, and four of these checks limit the conclusions: the negative-control result for PTSD, the comparison with other diagnoses, the sensitivity of the paroxysmal tachycardia estimates to instrument filtering, and the palpitations comparator. A data error affecting one trait was found through such checks, corrected and documented (Section 2.10). All data are public.

The limitations are as follows. The AF associations were known before the plan for this phase was written and are not prespecified discoveries. The size of the paroxysmal tachycardia associations depends on the filtering rule, and the endpoint combines supraventricular and ventricular tachycardia. The evidence for PTSD and AF is weaker than for depression and anxiety. Depression and anxiety could not be separated in a joint model because the instruments were weak. Several cardiac GWAS were small (about 31,000 participants for QRS duration and 36,000–59,000 for heart rate variability, exercise heart rate and left atrial measures), and the resting heart rate file covered only about 4.9 million variants; small effects on these traits cannot be excluded. Sick sinus syndrome had low heritability precision (Z = 3.3), and the two supraventricular subtypes had too few cases for informative estimates. The multivariable models with many mediators had weak instruments; mediation by a binary trait is approximate; multivariable MR was not corrected for sample overlap, and the conditional F statistics assume zero sampling covariance between exposures, although the identified model was robust to this assumption. Colocalization assumed a single causal variant per trait, was not followed by conditional or multi-signal analysis because ancestry-matched linkage disequilibrium references were not available for all GWAS, and was sensitive to the prior at the flagged loci. MR-Egger could not be used because I²GX was low, and the assessment of pleiotropy rests on the weighted median, CAUSE, leave-one-out analysis and the negative controls. Heart rate, QT interval and blood pressure are altered by antidepressant, antipsychotic and antihypertensive drugs, and summary statistics do not allow these effects to be removed. The exposure and outcome GWAS shared cohorts (Table S13). MRlap corrects for the resulting bias in all five associations. Analyses in non-overlapping samples were possible only for depression, with AF and, post hoc, with paroxysmal tachycardia in UK Biobank; none was available for anxiety or PTSD. The UK Biobank replication used an estimator chosen after the main results were known, although before its data were opened. It had few cases, its outcomes had low heritability precision, and the estimate under the originally prespecified filter was null for the reason given in Section

3.1. The comparison with palpitations is indirect evidence about detection and does not measure it. P-wave duration was analysed after the other results were known. P-wave duration, QRS duration and the European-ancestry QT measures came from a GWAS adjusted for height and body mass index; because psychiatric liability affects body mass index, MR with these outcomes may be biased by adjustment for a heritable covariate. The QT interval GWAS included participants of non-European ancestry. This affects the analyses involving QT: genetic correlation and MR used a European linkage disequilibrium reference, and the colocalization of the *FADS1/FADS2* locus with the QT interval combines ancestries with different linkage disequilibrium. Finally, the data are from populations of predominantly European ancestry, and genetic liability to a disorder is not the same as its symptoms during an episode.

## 5. Conclusions

Genetic liability to depression and anxiety was associated with higher odds of atrial fibrillation and paroxysmal tachycardia. The prespecified unfiltered analysis replicated the association of depression with paroxysmal tachycardia in an independent sample, but the estimate was null after variant-level filtering and liability to depression was associated about as strongly with a palpitations code; detection related to symptoms is an untested explanation. We found no robust evidence of mediation through the measured cardiac traits. Two-step analyses suggested a possible contribution of smoking initiation to the association between depression and atrial fibrillation. Whether acute emotional states trigger arrhythmia requires studies with time-resolved measurement of mood and rhythm.

## Supporting information

STROBE-MR and STREGA reporting checklists

## Supplementary Materials

The following supporting information is available online with this preprint: Figure S1: CACNA1C region: PP.H3 and PP.H4 for all psychiatric–cardiac pairs, and colocalization with CACNA1C expression in GTEx v8 heart and brain tissues; Figure S2: Depression and sick sinus syndrome at the loci that drove the nominal association in the earlier phase; Figure S3: Direct effects from the joint multivariable models; Figure S4: Scatter plots of variant effects on exposure and outcome for the five associations that met the MR criteria; Figure S5: Funnel plots for the five associations; Figure S6: Leave-one-out IVW estimates for the five associations; Table S1: Data sources; Table S2: MR estimates; Table S3: CAUSE and MRlap; Table S4, comparison with 927 FinnGen endpoints; Table S5, genetic correlation and heritability; Table S6, classification of the 47 shared loci and colocalization; Table S7, CACNA1C region; Table S8, mediation analyses; Table S9, cell-type and gene-set analyses; Table S10, minimum detectable effects; Table S11, leave-one-out and I^2^GX; Table S12, IVW estimates under three variant-level Steiger rules; Table S13, cohorts shared between exposure and outcome GWAS; Table S14, P-wave duration and European-ancestry QT; Table S15, correction of the QT allele labels; Table S16, replication in UK Biobank. The STROBE-MR and STREGA checklists are provided as separate files.

## Author Contributions

Conceptualization, J.H.; methodology, J.H. and J.W.; software, Y.W.; formal analysis, Y.W.; data curation, Y.W. and Y.M.; validation, Y.M.; writing—original draft preparation, J.H.; writing—review and editing, J.H. and H.Z.; supervision, H.Z.; project administration, J.H.; funding acquisition, J.H. J.H. and J.W. contributed equally. All authors have read and agreed to the published version of the manuscript.

## Institutional Review Board Statement

Ethical review and approval were waived for this study because it used only lawfully obtained, publicly available, anonymised summary-level data and involved no contact with participants and no individual-level records (Measures for the Ethical Review of Life Science and Medical Research Involving Humans, National Health Commission and three other ministries, China, 2023, Article 32). Each contributing study obtained ethical approval, as described in the original publications.

## Informed Consent Statement

Not applicable. The study used only published summary-level data; each contributing study obtained informed consent, as described in the original publications.

## Data Availability Statement

This study analysed publicly available GWAS summary statistics; sources and accession numbers are listed in Table S1. The results generated in this study are provided in the article and in Supplementary Tables S2–S16. The analysis plan, the execution addenda, all scripts and the SHA-256 log are deposited in Zenodo at https://doi.org/10.5281/zenodo.24665453; those of the first phase are at https://doi.org/10.5281/zenodo.24449573. The files of the first deposit are under restricted access during peer review and will be made public when the article is published.

## Acknowledgments

We want to acknowledge the participants and investigators of the FinnGen study. We thank the Psychiatric Genomics Consortium, UK Biobank, the Pan-UK Biobank team, GSCAN and the other studies listed in Table S1 for making their summary statistics available. During the preparation of this study, the authors used Claude (Anthropic; Claude Opus 5.5) for the purposes of writing and testing analysis code and writing the R code for the figures and supplementary tables. The prompts were descriptions of each analysis step as specified in the analysis plan and its addenda (deposited in Zenodo), and of the figure layout, colours and fonts. The authors have reviewed and edited the output and take full responsibility for the content of this publication.

## Abbreviations

The following abbreviations are used in this manuscript:

AF: atrial fibrillation
CAUSE: Causal Analysis Using Summary Effect estimates
CI: confidence interval
ECG: electrocardiographic
eQTL: expression quantitative trait locus
GWAS: genome-wide association study
HRV: heart rate variability
IVW: inverse-variance weighted
LA: left atrial
MR: Mendelian randomization
OR: odds ratio
PT: paroxysmal tachycardia
PTSD: post-traumatic stress disorder
QTc: heart-rate-corrected QT interval
WM: weighted median

