## Supplementary Figures S1-S6 for "Genetic liability to Psychiatric Traits and Cardiac Arrhythmias: A Mendelian Randomization Study"

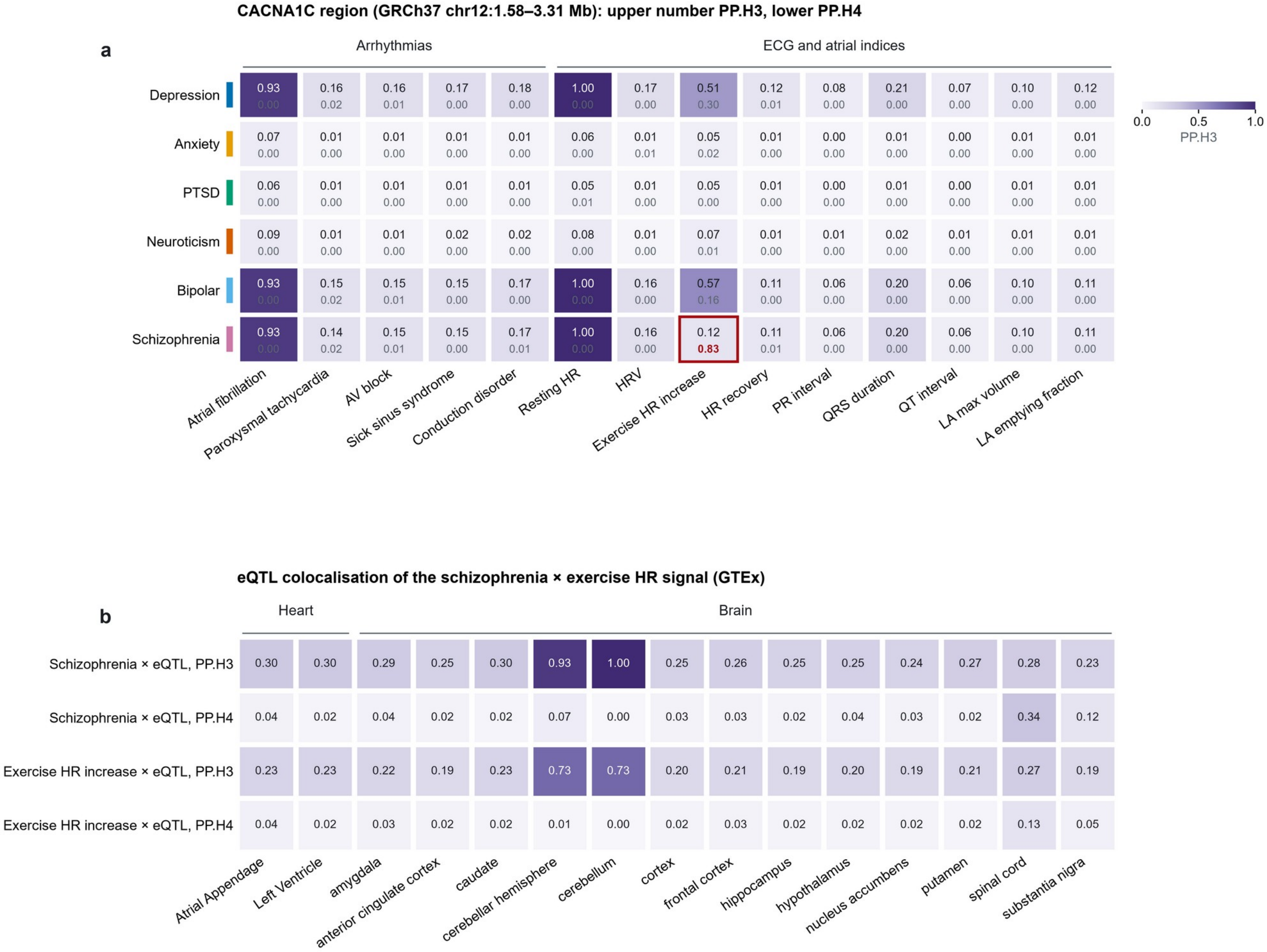


Figure S1. *CACNA1C* region: PP.H3 and PP.H4 for all psychiatric–cardiac pairs, and colocalization with *CACNA1C* expression in GTEx v8 heart and brain tissues.

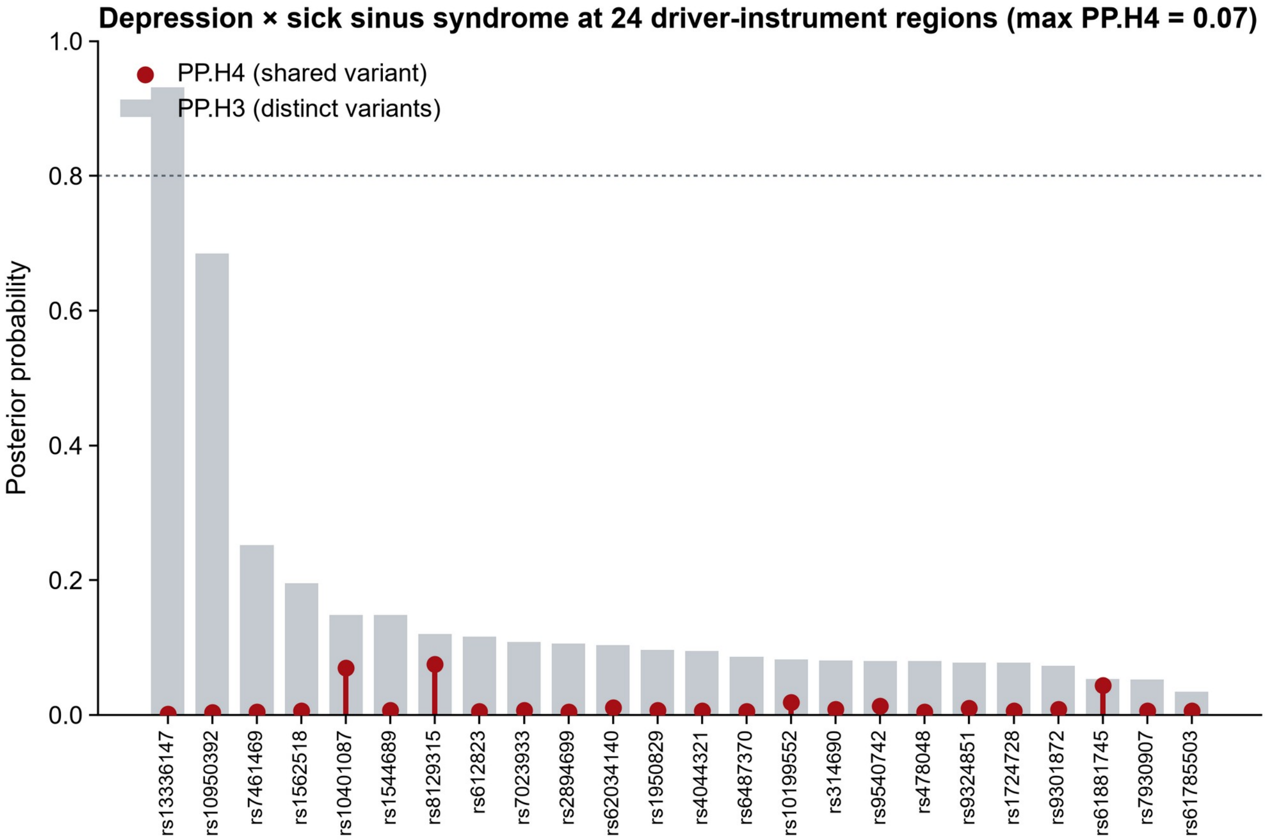


Figure S2. Depression and sick sinus syndrome at the loci that drove the nominal association in the earlier phase (all PP.H4 $< 0.08$).

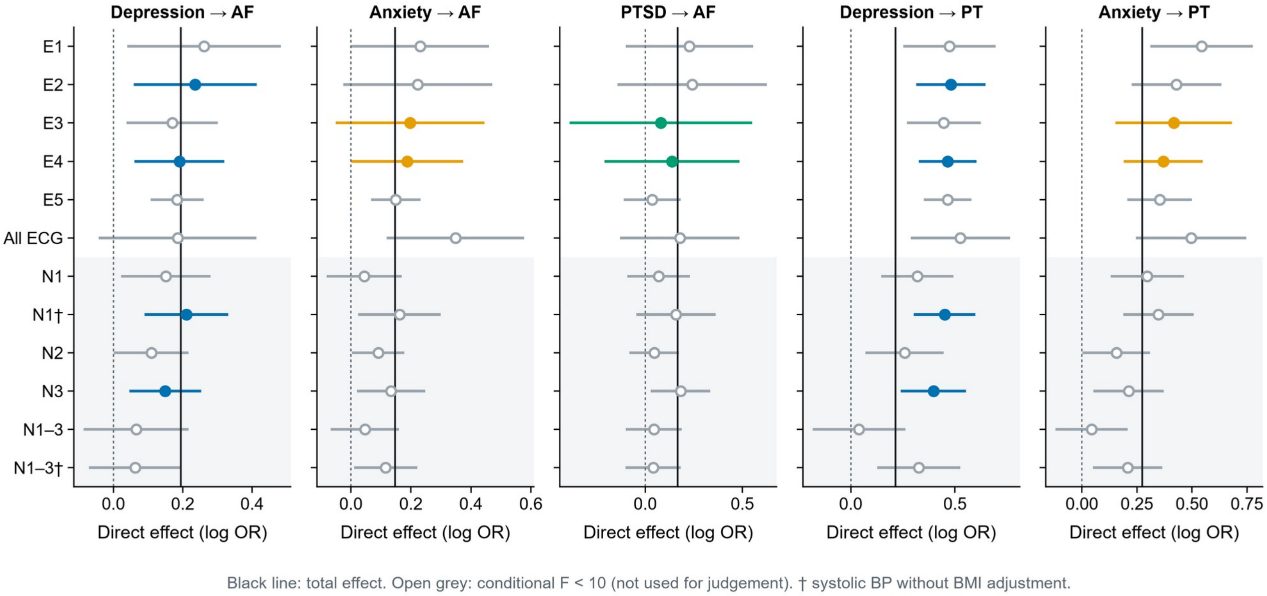


Figure S3. Direct effects from the joint multivariable models. Models with a conditional F below 10 are marked and were not interpreted.

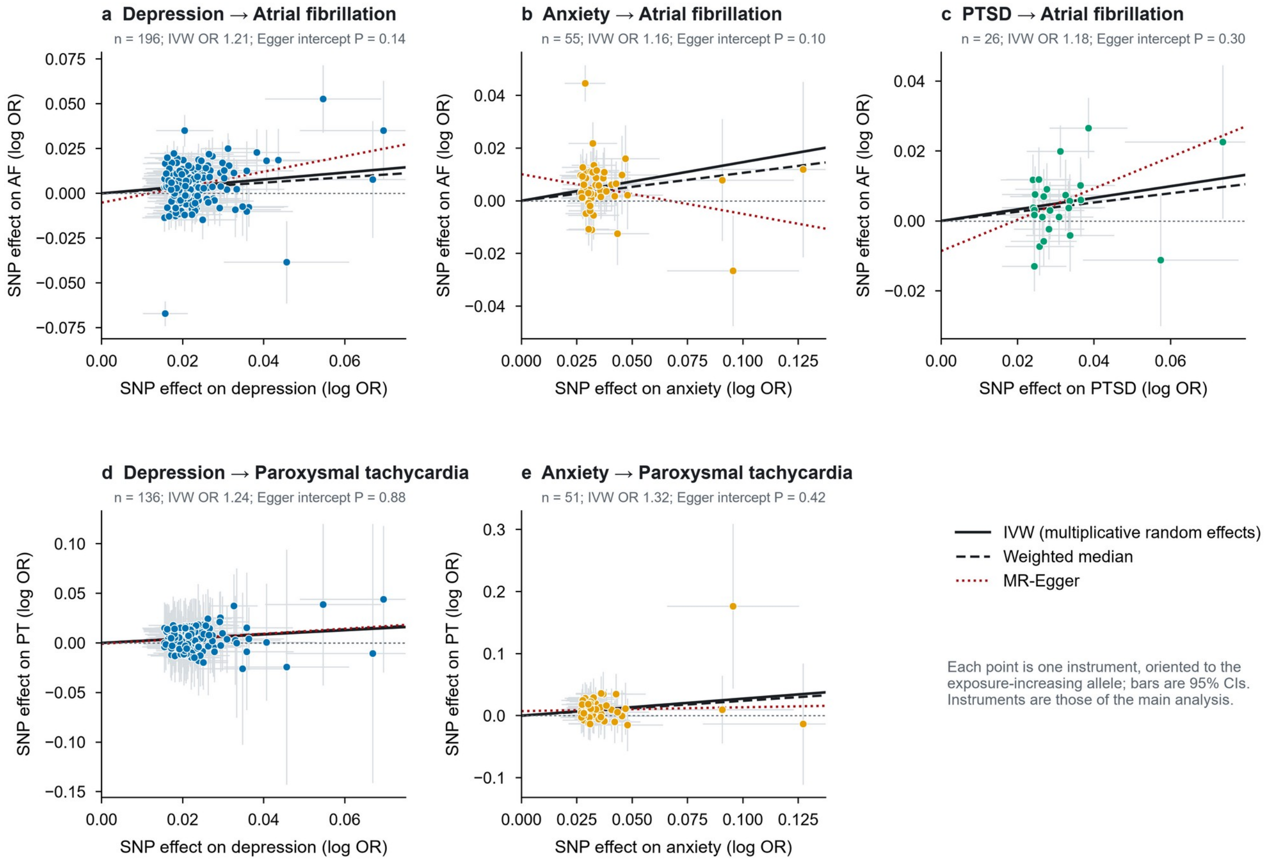


Figure S4. Scatter plots of variant effects on exposure and outcome for the five associations that met the MR criteria, with the variants of the prespecified analyses. MR-Egger not interpreted ($I^2GX < 0.6$; Table S11c).

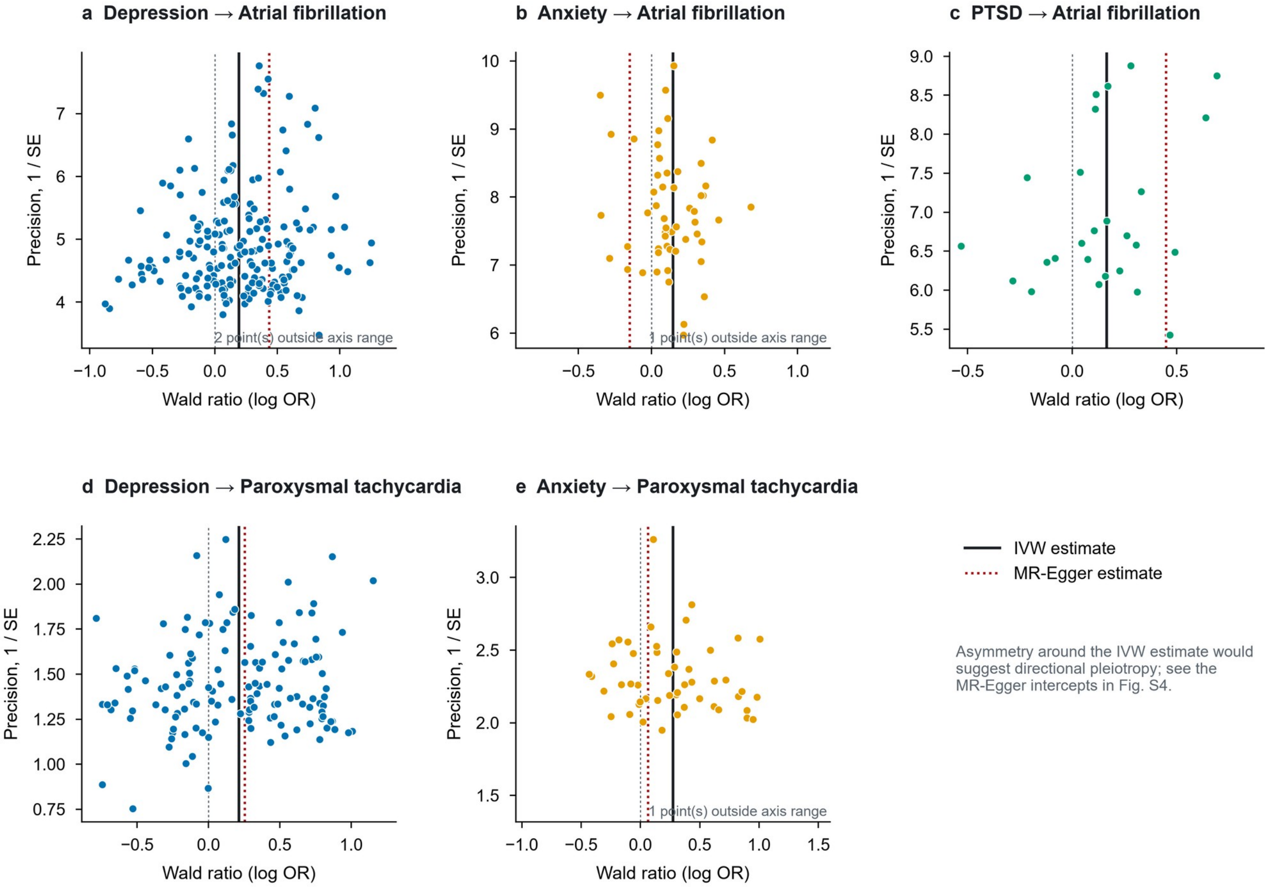


Figure S5. Funnel plots for the five associations.

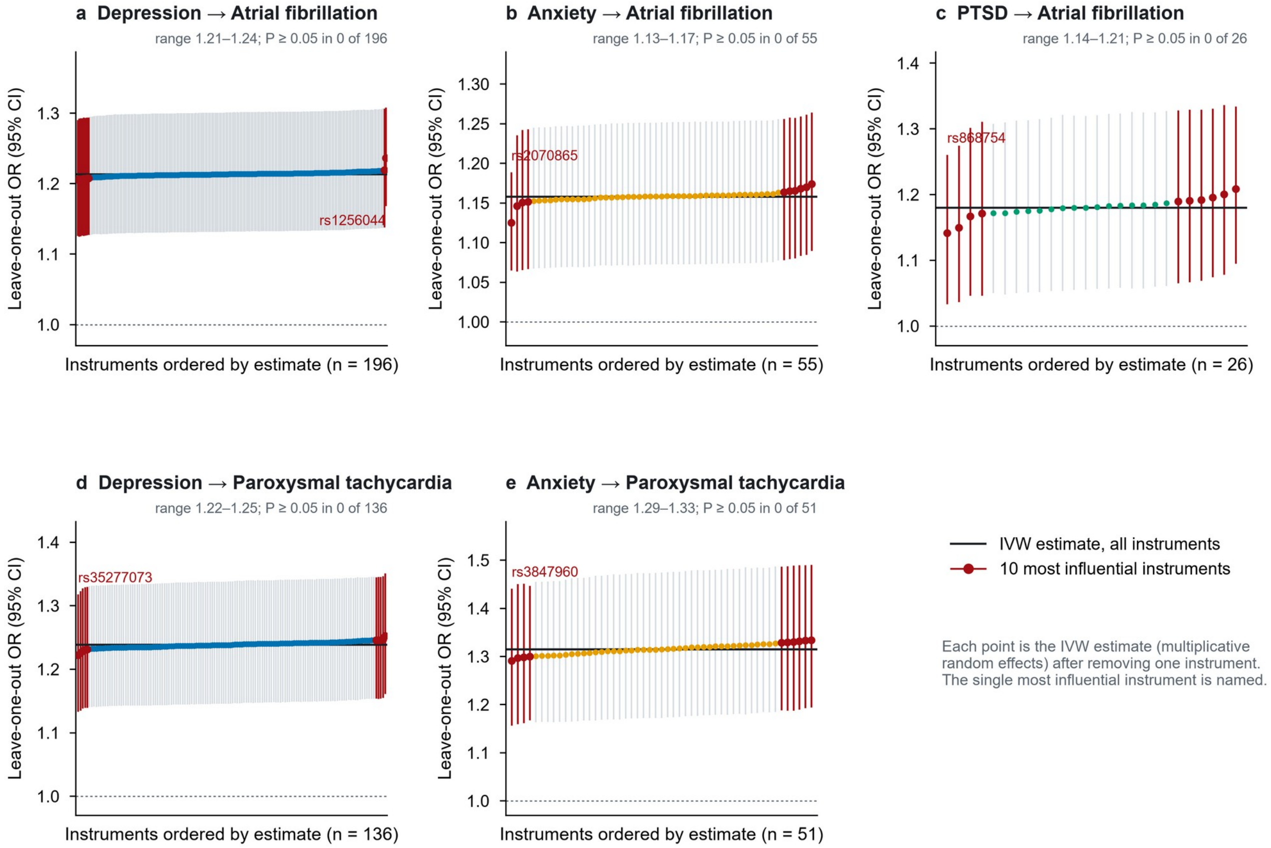


Figure S6. Leave-one-out IVW estimates for the five associations.
