## Supplementary material for "Genetic liability to Psychiatric Traits and Cardiac Arrhythmias: A Mendelian Randomization Study": STROBE-MR and STREGA reporting checklists

### Reporting checklists: STROBE-MR and STREGA

Manuscript: Genetic liability to Psychiatric Traits and Cardiac Arrhythmias: A Mendelian Randomization Study. Locations refer to sections of the manuscript. [Add page and line numbers once the text is final.]

#### STROBE-MR

Items as in Skrivankova et al., BMJ 2021;375:n2233.

| Item | Requirement | Location | How it is addressed |
| --- | --- | --- | --- |
| 1 | MR named in title or abstract | Title; Abstract | Title or abstract states "Mendelian randomization" |
| 2 | Background, why MR | Introduction ¶1–2 | Clinical comorbidity; confounding and reverse causation in observational data; what earlier MR studies left open |
| 3 | Objectives, prespecified hypotheses | Introduction ¶3; Methods 2.1 | Objectives stated; hypotheses H8–H12 fixed in the plan; known, prespecified and post hoc results labelled |
| 4a | Setting of each data source | Methods 2.2; Table S1 | Consortium, cohort, ancestry, dates per GWAS |
| 4b | Participants, sample size, power | Methods 2.2; Table S1; Tables S10, S10b, S14c | Case/control or N per GWAS; minimum detectable effects in the units of the outcome GWAS |
| 4c | Genetic variants: QC and selection | Methods 2.3 | $P < 5 \times 10^{-8}$, $F > 10$, clumping $r^2 < 0.001$ / 10,000 kb, MHC excluded, palindromic variants removed; variant-level Steiger filtering by phase |
| 4d | Assessment of exposures and outcomes | Methods 2.2; Table S1 | Case definitions (FinnGen endpoint codes, PGC criteria), ECG and LA phenotyping |
| 4e | Ethics | Institutional Review Board Statement | Public summary data; original approvals |
| 5 | IV assumptions | Methods 2.3–2.4 | Relevance, independence, exclusion restriction; assumptions of each sensitivity method |
| 6a | Quantitative variables, scale | Methods 2.3; Table S10b | Binary exposures: OR per unit increase in log odds; continuous outcomes in the units of the source GWAS; MRlap on a standardised scale |
| 6b | Handling of variants, weights | Methods 2.3, 2.9 | Harmonisation (action 2); variant-level Steiger filtering in the later analyses only; inverse-variance weights; post hoc comparison of three filtering rules (Table S12); correction of an allele-label error in the QT file (Methods 2.10; Table S15) |
| 6c | MR estimator | Methods 2.3, 2.7 | IVW with multiplicative random effects; MVMR for mediation |
| 6d | Missing data | Methods 2.3, 2.6 | Variants missing in outcome dropped; no proxies in main MR (proxies $r^2 \geq 0.8$ only in PC104) |
| 6e | Multiple testing | Methods 2.3; Table 1 | BH within prespecified families; family and number of tests given for each main result |
| 7 | Assessing assumptions | Methods 2.3, 2.4, 2.7 | F statistics, conditional F for MVMR with covariance sensitivity, Cochran Q, Steiger, negative-control outcomes, CAUSE; MR-Egger not interpreted because $I^2GX < 0.6$ |
| 8 | Sensitivity and additional analyses | Methods 2.4, 2.9 | WM, MR-Egger, MR-PRESSO, non-overlapping samples, MRlap, CAUSE, comparison with 927 FinnGen endpoints, reverse MR, LDSC, coloc with prior sensitivity, gene-set tests; post hoc replication in UK Biobank with a symptom-code comparator |
| 9a | Software | Methods 2.11 | R, TwoSampleMR, MRPRESSO, MRlap, CAUSE 1.2.0, GenomicSEM, coloc, PLINK; Python 3.11; versions in sessionInfo files |
| 9b | Preregistration | Methods 2.1 | Plan frozen 27 November 2026; addenda 1–26 with dates and SHA-256; Zenodo 10.5281/zenodo.24665453; described as prespecified, not preregistered |
| 10a | Numbers at each stage | Results 3.1; Tables S2, S12 | Instruments clumped, harmonised, Steiger-removed, used |

| | | | |
|---|---|---|---|
| 10b | Summary statistics | Table S1 | N, cases, $h^2$ (LDSC) |
| 10c | Heterogeneity across meta-analysed sources | Table S1 | Cite source GWAS heterogeneity reports |
| 10d | Two-sample similarity, overlap | Methods 2.2, 2.4, 2.9; Tables S13, S16; Discussion, limitations | Cohorts shared between exposure and outcome GWAS (Table S13); MRlap; non-overlapping samples for depression with AF and, post hoc, with paroxysmal tachycardia in UK Biobank (Table S16) |
| 11a | Variant–exposure and variant–outcome associations | Tables S11b, S12; Zenodo | Per-variant and leave-one-out tables |
| 11b | MR estimates on interpretable scale | Results 3.1; Table 1; Figure 2 | OR per unit increase in log odds of the exposure with 95% CI |
| 11c | Absolute risk | Methods 2.3 | Not estimated; the text states that the scale cannot be converted directly into absolute risk |
| 11d | Plots | Figure 2; Figures S4–S6 | Forest plots, dot matrix; scatter plots in supplement |
| 12a | Validity of assumptions | Results 3.1 | Steiger direction, negative controls (PTSD and tanning), $I^2$GX |
| 12b | Additional statistics | Tables S2, S8, S11c | Q, F, conditional F, $I^2$GX |
| 13a | Robustness | Results 3.1; Figure 2c; Tables S12, S16 | WM, non-overlapping samples, CAUSE, MRlap, leave-one-out, three variant-filter rules; replication in UK Biobank |
| 13b | Other analyses | Results 3.2–3.4; Table S14 | Cardiac measures including, post hoc, P-wave duration and European-ancestry QTc; shared loci; mediation |
| 13c | Causal direction | Results 3.1–3.2; Figures 2d, 3c | Reverse MR for arrhythmias and ECG indices |
| 13d | Non-MR comparison | Introduction ¶1; Discussion ¶2–3 | Observational evidence and earlier MR studies compared |
| 13e | Additional plots | Figures S4–S6 | Scatter, funnel and leave-one-out plots |
| 14 | Key results | Discussion ¶1 | Associations with AF and paroxysmal tachycardia; no MR effect detected on the measured cardiac traits; indirect effect through smoking initiation |
| 15 | Limitations | Discussion, limitations paragraph | Known-before-plan status of AF results, sensitivity to instrument filtering, symptom-driven diagnosis of paroxysmal tachycardia, post hoc status of the replication, pleiotropy, power of small cardiac GWAS, weak MVMR instruments, coloc assumptions, medication, ancestry |
| 16a | Interpretation | Discussion ¶2–5 | Comorbidity framing; position among other diagnoses; mechanism not identified |
| 16b | Mechanism | Discussion ¶5 | Lifelong liability versus episodic symptoms; triggering not tested |
| 16c | Clinical relevance | Discussion ¶6 | No change to treatment or screening supported; relevance of smoking noted |
| 17 | Generalisability | Discussion, limitations paragraph | Predominantly European ancestry; the QT interval GWAS is multi-ancestry |
| 18 | Funding | Funding | Grants; funders of source GWAS acknowledged |
| 19 | Data and code | Data Availability Statement | GWAS accessions; code, plan and hash log on Zenodo |
| 20 | Conflicts of interest | Conflicts of Interest | All authors |

### STREGA

Items as in Little et al., PLoS Med 2009;6:e1000022. The study uses published summary statistics only, so items about genotyping and individual participants are answered by reference to the source GWAS.

| Item | Requirement (STREGA addition in italics) | Location | How it is addressed |
|---|---|---|---|
| 1 | Title and abstract | Title; Abstract | Design named; balanced summary |
| 2 | Background | Introduction | As STROBE-MR item 2 |
| 3 | Objectives; first report or replication | Introduction ¶2–3 | AF associations replicate earlier reports and were known from the earlier phase; the other analyses are |

| | | | |
|---|---|---|---|
| | | | new |
| 4 | Study design | Methods 2.1 | Two-sample MR and genetic correlation on summary statistics |
| 5 | Setting | Table S1 | Cohorts, recruitment periods per source GWAS |
| 6 | Participants; selection of subsets | Methods 2.2 | Non-UK Biobank MDD subset used for the non-overlap analysis |
| 7 | Variables; variant nomenclature, stratification variables | Methods 2.2, 2.10; Tables S1, S15d | rsID and GRCh37 positions; ancestry of each data set in Table S1; effect-allele labels of all files audited against reference-panel frequencies |
| 8 | Data sources; genotyping platform, calling, error rates | Table S1 | Not performed by us; refer to each source GWAS; our QC (INFO, palindromes, duplicates, low N, MHC) in Methods |
| 9 | Bias; pharmacotherapy for quantitative traits | Discussion, limitations paragraph | Medication effects on HR, QT and BP cannot be removed from summary data; stated |
| 10 | Study size | Table S1; Tables S10, S10b | N per GWAS; minimum detectable effects |
| 11 | Quantitative variables; treatment effects | Methods 2.2–2.3 | Units and scales as in source GWAS; SBP with and without BMI adjustment |
| 12a | Statistical methods; software and versions | Methods 2.11 | As STROBE-MR 9a |
| 12b–e | Subgroups, missing data, sensitivity | Methods 2.3–2.9 | As STROBE-MR 6–8 |
| 12f | Hardy–Weinberg equilibrium | Methods 2.2 | Not assessable from summary data; source GWAS QC cited |
| 12g | Genotype or haplotype inference | Table S1 | Imputation reference panels of source GWAS |
| 12h | Population stratification | Methods 2.4; Table S5b | Negative-control outcomes; LDSC intercepts reported; source GWAS adjusted for principal components |
| 12i | Multiple comparisons | Methods 2.3 | BH within prespecified families; Bonferroni in the detectable-effect table |
| 12j | Relatedness | Table S1 | Handled in source GWAS (e.g. BOLT-LMM, REGENIE) |
| 13 | Participants; genotyping attempted and successful | Table S1 | Refer to source GWAS |
| 14 | Descriptive data; by genotype | — | Not applicable to summary-statistics MR |
| 15 | Outcome data; by genotype | Tables S11b, S12 | Per-variant outcome associations |
| 16 | Main results; multiple-comparison adjusted results | Results; Tables S2–S8 | q values reported throughout |
| 17 | Other analyses; summary of all analyses, where to access | Figure 6b; Supplementary Tables; Zenodo | Every prespecified test listed with verdict |
| 18 | Key results | Discussion ¶1 | As STROBE-MR 14 |
| 19 | Limitations | Discussion, limitations paragraph | As STROBE-MR 15 |
| 20 | Interpretation | Discussion ¶2–5 | As STROBE-MR 16 |
| 21 | Generalisability | Discussion, limitations paragraph | Predominantly European ancestry; the QT interval GWAS is multi-ancestry |
| 22 | Funding | Funding | As STROBE-MR 18 |
